# Integrated Multi-omics reveal a Pericyte-centered Molecular Signature in Diabetic Microangiopathy

**DOI:** 10.64898/2026.12.15.26370564

**Authors:** Ludovic Boas, Konstantinos Theofilatos, Thakorn Pruktanakul, Sara G Romeo, Aman Pooni, Sharmin Alhaque, Ilaria Secco, Sadiq Khawaja, Rafael Oexner, Steven Lynham, Lingfang Zeng, Chan Ning Lee, Timothy L. Jackson, Bijan Modarai, Andriana Margariti, Mauro Giacca, Ajay M Shah, Anna Zampetaki

## Abstract

Microvascular impairment is a major complication of diabetes mellitus. We recently demonstrated that human blood vessel organoids (BVOs) can capture key aspects of the microvasculature, respond rapidly to metabolic rewiring and following treatment with diabetic media display the hallmark characteristics of diabetic microvascular dysfunction.

In this study, we establish a framework for the integration of multi-omics datasets, scRNA-seq, Spatial Transcriptomics (ST) and proteomics and provide an atlas of key mediators of diabetic microangiopathy. Here, for the first time, using BVOs as a human model of the microvasculature, we define the specialized profile of functional and proliferative pericytes (PCs) based on their transcriptomic programmes and spatial cellular context. This functional PC profile was also confirmed in adult human tissue datasets. The association of the key functional pericyte marker (FAM162B) with microvascular dysfunction was further validated in All of US (AoU) cohort by correlating carriers of loss-of-function variants of this gene with elevated risks of microvascular dysfunction-related disorders and decreased levels of eGFR.

Finally, the ST signature we have identified was interrogated in the large clinical cohorts of UK Biobank and AoU. We determine its association with diabetic retinopathy and nephropathy to define critical effectors of diabetic microangiopathy and their link to cardiovascular risk.

## Introduction

The microvasculature is an integral part of every organ. It shapes the local microenvironment and plays an essential role in tissue perfusion and homeostasis^1^. Capillaries consisting of endothelial cells (ECs) and pericytes (PCs) form complex networks in the microvasculature^2^. Deposition of extracellular matrix (ECM) by both cell types leads to the formation of basement membrane, a dynamic substrate that can adapt and respond to stimulation^3^. Microvascular dysfunction is a major complication in diabetes mellitus^4^. Although the molecular mechanisms of microangiopathy are not well understood, structural remodelling through loss of EC-PC interaction in the capillaries^5,6^ and thickening of the basement membrane are readily detected in diabetic clinical specimens^7,8^.

Delineating the mechanisms involved in EC-PC interactions is a challenging task as PCs are highly plastic and display heterogeneity based on the local microenvironment^9^. However, pericyte phenotypes have not been studied under the effect of a diabetic high-glucose environment. The absence of specific pericyte markers has hampered efforts for their characterization^10^. Hence, pericyte morphology and location were mostly taken into consideration for their classification. Lately, the development of single-cell RNA sequencing (scRNA-seq) technologies has offered new insights into the heterogeneity of pericytes and their cellular states. Based on the molecular signatures of specialized human vascular cells^11^, the emerging concept is that function rather than anatomical location is the major driver of human pericyte transcriptional identity^12^. Notably, no comparable transcriptional specialization of pericytes was detected in mice; therefore, a human tissue model is needed for such studies.

Human Blood vessel organoids (BVOs) derived from induced pluripotent stem (iPS) cells have emerged as a promising model of the microvasculature^8^. We recently demonstrated that BVOs capture key features of the microvasculature and respond rapidly to metabolic rewiring^13^. Further studies in our group revealed that diabetic media-treated BVOs display the hallmark characteristics of diabetic microvascular dysfunction^14^.

Here, we establish a multi-omics workflow that integrates analysis of BVO scRNA-seq, spatial transcriptomic (ST) and proteomic analyses to provide an atlas of key mediators of diabetic microangiopathy. Analysis of gene expression in the context of microvascular tissue in BVOs and spatial deconvolution of the cellular content using scRNA-seq data enabled us to define the molecular signature of functional PCs, and proliferative PCs in the microvasculature.

Furthermore, transcription factor (TF) activity and inferred regulatory network analysis revealed a panel of downstream first-level targets in each spatial niche. In a clinical setting these targets were then interrogated in the UK Biobank (UKB) and the All of US (AoU) cohorts. ST specific effectors showed higher expression in diabetic microangiopathy. An increased association with adverse events as assessed by the 10 -year hazard ratio for heart failure (HF) and cardiovascular diseases (CVD), was also detected, further highlighting their importance in the cardiovascular system.

## Methods

### Generation of Blood Vessel Organoids

BVOs were generated from iPS cells using the protocol established by Wimmer et al, 2019^8^. The KOLF2 human iPS cell line was obtained from the Wellcome Trust Sanger Institute. IPS cells were plated on Matrigel-coated (ATCC, ACS-3035) 6-well plates and cultured using the StemMACS iPS Brew-XF system (Milteney Biotech, 130-104-368). For differentiation to BVOs, iPS cells were seeded into Ultra-low adherent 6-well plates (Appleton Woods, 3471) in Aggregation Media to form cell aggregates (average diameter 50-150 µm) for approximately 24 hours. Aggregates were collected by gravitation (Day 0) and resuspended into the mesodermal induction media (N2B27 Media supplemented with 12 μM CHIR (Tocris Bioscience, cat. no. 4423) and 30 ng/ml BMP4 (ThermoFisher, PHC9534)^8^. On day 3, the aggregates were collected by gravitation and plated in N2B27 media supplemented with 100 ng/ml VEGFA (Peprotech, 100-20) and 2 μM Forskolin (R&D system, 1099) for vascular lineage promotion. On day 5, the aggregates were embedded in a substrate of Collagen I-Matrigel (Advanced BioMatrix, 5005) (ratio 4:1) with StemPro-34 SFM (Gibco, 10639011) supplemented with 15% FBS (Thermo, 10500064), 100 ng/ml VEGFA and 100 ng/ml FGF2 (Milteney Biotech, 130-093-841) to induce vascular network (VN) formation^8^. Vascular sprouting appeared within two days in all preparations. Fresh media was provided after three days and then every other day. VNs were established between days 10 to 12 and extracted from the Matrigel to a 96-well ultra-low-attachment plate (2BScientific, MS-9096UZ), where they self-assembled to BVOs.

For the P206 model, PFKFB3 knockout BVOs and their isogenic control BVOs were cultured in StemPro-34 SFM Complete supplemented with 15% FBS, 100 ng/ml VEGFA and 100 ng/ml FGF2 and harvested on Day5.

### Diabetic media treatment

Diabetic media treatment was performed as previously described^14^. Briefly, for normoglycemia (‘Normal’) treatment (NOR), BVOs were cultured in StemPro-34 SFM Complete with 15% FBS, 100ng/ml VEGFA, and 100ng/ml FGF2 supplemented with 20mM D-Mannitol (AcrosOrganics, 125340010). D-Mannitol was used as an osmotic control^8^. A 7-day treatment was performed.

For diabetic media treatment, BVOs were cultured in StemPro-34 SFM Complete with 15% FBS, 100ng/ml VEGFA, and 100ng/ml FGF2 supplemented with 20mM D-(+)-Glucose (Sigma-Aldrich, G7021), 1ng/ml IL-6 and 1ng/ml TNFα^8^. The treatment started 3 days after VN extraction, and fresh media were provided every other day. As the media conferred both hyperglycemia and low cytokine treatment, they were termed ‘diabetic media’. A 7-day treatment was performed. The glucose levels in the diabetic media model the grade 4 serum hyperglycemia in patients and the proinflammatory cytokines, the increased levels of IL6 and TNFα that are observed in the vitreous and plasma of patients with diabetic retinopathy^8,15^.

### EdU Labelling

Proliferating cells in BVOs were labelled using the Click-iT EdU Imaging Kit (Invitrogen, C10340). On the day of harvest, individual BVOs were transferred to a 96-well plate (one BVO per well). BVOs were cultured in StemPro34 complete medium supplemented with 15% FBS and Normal/Diabetic treatment conditions. Medium was pre-warmed for 20 min at 37 °C. EdU stock solution (10 mM) was added to the pre-warmed medium at a 1:1000 dilution to obtain a final EdU concentration of 10 µM (1 µL of 10 mM EdU per 1 mL medium). BVOs were incubated in 100–150 µL of EdU-containing medium per well for 5 h.

Following EdU incubation, BVOs were transferred individually into labelled microcentrifuge tubes and processed under a chemical hood. Organoids were washed once with 500 µL PBS for 5 min and fixed in 4% paraformaldehyde (PFA) in PBS (200 µL per tube) for 1 h at RT. After fixation, PFA was removed and organoids were washed twice with 500 µL PBS. Fixed BVOs were stored at 4 °C before embedding in gelatin and cryosectioning for downstream EdU detection and immunofluorescence analysis.

### Immunofluorescence and confocal imaging

BVOs were fixed in 4% PFA, cryoprotected in 20% sucrose, embedded in gelatine, and sectioned at 20 µm thickness as described previously^13^. Immunofluorescence staining was performed on cryosections using primary and secondary antibodies listed in Supplemental Tables S1–S2. Nuclei were counterstained with DAPI, and sections were mounted in Fluoromount-G. Images were acquired using a Spinning Disk Confocal microscope (Andor BC43) with 10×/0.45 NA, 20×/0.8 NA, or 60×/1.42 NA oil-immersion objectives. Excitation was provided by 405, 488, 561, and 638 nm laser lines, and images were collected on a 16-bit sCMOS detector (2048 × 2048 pixels). Z-stacks were acquired at 1 µm intervals for 10× and 20× imaging, and 0.5 µm intervals for 60× oil-immersion imaging. Images were visualised using Imaris Viewer (v10.2.0) with only linear adjustments applied.

### RT-qPCR

RT-qPCR was performed using TaqMan Gene Expression Assays, and the specific assays used in this study are listed in Supplemental Table S3. Total RNA was extracted using the PureLink RNA Mini Kit (Thermo Fisher Scientific, 12183018A) following the manufacturer’s instructions, and cDNA was synthesised using the High-Capacity cDNA Reverse Transcription Kit (Thermo Fisher Scientific, 4368813). Reactions were run using TaqMan Master Mix (Thermo Fisher Scientific, 4444557) on a StepOnePlus Real-Time PCR System under the following cycling conditions: 95 °C for 10 min, followed by 40 cycles of 95 °C for 15 s and 60 °C for 1 min. Beta-Tubulin was used as the endogenous control for normalisation.

### Single-cell RNA sequencing processing and integration

Single-cell RNA-sequencing (scRNA-seq) data from two independent BVO studies were analysed. The first dataset consisted of the publicly available diabetic BVO scRNA-seq dataset generated by Nikolova et al^16^ and the second was obtained from Naderi-Meshkin et al^17^. Human reference genome version 38 (GRCh38) was used to map the reads using Cell Ranger software (version 5.1.2) from 10x Genomics. For both datasets, Seurat (v4.3.0)^18^ was used for preprocessing, quality control, normalisation, integration, and downstream analysis.

Cells from both studies were retained if they met the following quality thresholds: >2,000 detected genes (nFeature), <100,000 UMIs (nCount), and <10% mitochondrial transcript content. All datasets were normalised using *LogNormalize* with a scale factor of 10,000. Highly variable genes were identified using the *vst* method (2,000 features), and all genes were scaled before dimensionality reduction.

Principal component analysis (PCA) was performed on the scaled expression matrix. Different methods were tested for integrating the two datasets following a recent benchmarking pipeline^19^ to balance between batch correction and preservation of biological variability and the Harmony method (2.0.4) was selected. Harmony embeddings (dimensions 1–30) were used for neighbour graph construction (*FindNeighbors*) and clustering (*FindClusters*, resolution = 0.5). Uniform manifold approximation and projection (UMAP) was computed using the same Harmony dimensions to generate a shared low-dimensional representation of the integrated dataset. All downstream visualisations, including UMAP plots, Feature plots and dot plots, were generated using Seurat’s *DimPlot* function.

Differential expression analysis was performed on Harmony-integrated clusters using Seurat’s *FindAllMarkers* function. Genes were tested using Wilcoxon rank-sum statistics and filtered using an adjusted *p*-value threshold of ≤ 0.05. For each cluster, genes were ranked by average log-fold change, and the top markers were used for downstream functional analyses.

### Pathway enrichment analyses of significant DEGs in pericyte clusters with DAVID

Cluster-specific differentially expressed genes (DEGs) were submitted to DAVID (v6.8) for Gene Ontology (GO) and KEGG pathway enrichment analysis. Enriched terms were filtered using an adjusted *p*-value (Benjamini–Hochberg) ≤ 0.05 and ranked by GeneRatio. Dot plots were generated in R using *ggplot2(4.0.3)*, where dot size represents the number of DEGs associated with each term and colour intensity reflects the adjusted *p*-value.

### Cell-cell communication analyses with CellChat

Cell–cell communication in scRNA-seq data was analysed using CellChat v1.6.1^20^, an R package that infers, visualizes, and interprets cell–cell communication networks based on a curated ligand–receptor interaction database. A CellChat object was constructed using the normalised expression matrix and cluster identities. Overexpressed ligands, receptors, and ligand–receptor pairs were identified using CellChat’s statistical framework, and communication probabilities were computed using the standard pipeline. Signalling pathways were aggregated to infer outgoing and incoming communication patterns across clusters. Gene-level contributions to outgoing signalling were extracted to identify key ligand–receptor genes driving pericyte-specific pathways. Signalling network roles were computed for selected pathways, including CD46, NGF, CSPG4, and HGF, providing a pathway-level decomposition of functional involvement across cell populations. Heatmaps and network visualisations were generated using CellChat v2’s signalling role analysis functions and custom annotation scripts.

### Monocle 3 Trajectory and Pseudotime Analysis

Trajectory inference was performed using *Monocle 3*(1.4.23)^21-24^ to reconstruct lineage relationships and transcriptional transitions within the integrated BVO scRNA-seq dataset. The Seurat object containing normalised counts, dimensionality reductions, and cell-type annotations was converted into a cell_data_set (CDS) object using SeuratWrappers:as.cell_data_set. Gene expression matrices, cell metadata, and feature annotations were transferred directly from the Seurat object.

The CDS was preprocessed using preprocess_cds with principal component analysis (PCA), followed by reduce_dimension to compute a UMAP embedding consistent with the Seurat reduction. Cells were clustered using cluster_cells, and the UMAP graph was learned using learn_graph to generate a principal graph representing transcriptional trajectories. The root node was set to PC_like_4 after annotation of mural cell clusters, and pseudotime values were computed using order_cells.

Differential gene expression along pseudotime was assessed using graph_test. Significant genes were ranked by Moran’s I statistic and used for downstream visualisation, including pseudotime heatmaps and branch-specific gene modules. Gene modules were identified using find_gene_modules, and module scores were visualised across pseudotime and cell clusters.

Trajectory plots, pseudotime distributions, and branch-specific gene expression patterns were generated using Monocle 3’s plotting functions (plot_cells, plot_genes_in_pseudotime, and plot_cells with colour-by-module). All analyses were performed using the same UMAP embedding and clustering structure as the Seurat object to ensure consistency across scRNA-seq analyses. Slingshot (2.14.0) was also used to verify trajectory analysis.

### Transcription Factor (TF) and Pathway Activity Inference in scRNA-seq

TF and pathway activity inference was performed using the *decoupleR* R package (2.12.0)^25^. The human CollecTRI regulatory network was retrieved using get_collectri with split_complexes = FALSE. Log-normalised gene expression values from the integrated BVO scRNA-seq dataset were extracted from the Seurat RNA assay and converted to a gene × cell matrix.

TF activity scores were computed using the Univariate Linear Model (ULM) method implemented in run_ulm. For each TF–target interaction in the CollecTRI network, ULM fits a linear model predicting gene expression from TF–gene interaction weights. The moderated t-value of the slope was used as the TF activity score, with positive values indicating activation and negative values indicating repression. Only TFs with at least five target genes were retained (minsize = 5).

The resulting TF activity matrix was stored as a new Seurat assay (tfsulm), scaled using ScaleData, and visualised using UMAP embeddings. TF activity was compared with gene-level expression using paired FeaturePlots. Cluster-level TF activity profiles were generated by averaging TF scores across cells within each Seurat cluster. The top 50 most variable TFs across clusters were identified based on the standard deviation of mean activity values and visualised using heatmaps.

Pathway activity inference was performed analogously using PROGENy gene sets and the ULM method, generating pathway activity matrices for downstream visualisation and interpretation.

### Simulations after Perturbations of Transcription Factors and FAM162B

Simulations after knocking down transcription factors of interest were performed using CellOracle method^26^. To perform this step, we first transformed the Seurat object to AnnData object since CellOracle is a Python package. Python 3.10 was used for all analyses. CellOracle was run using k=200 for nearest neighbors, 3 cycles of propagation of the knockdown effect and i) the built-in TF human TF Gene Regulatory Network (GRN), ii) the custom reconstructed BVO GRN.

### Spatial Transcriptomics (GeoMx DSP) Profiling and Data Processing

Spatial transcriptomic profiling was performed using the NanoString GeoMx Digital Spatial Profiler (DSP) Whole Transcriptome Atlas (WTA) to quantify high-plex gene expression in formalin-fixed paraffin-embedded (FFPE) BVO tissue.

Two models of microvascular dysfunction were assessed: 1) diabetic media treatment (Diabetic) and the normoglycemic control (Normal)^14^ and 2) a genetic model of glycolysis inhibition, PFKFB3 knockout BVOs (P206) and the isogenic control KOLF2^13^. A total of 60 BVOs derived from 3 independent differentiation experiments for each group were used. For all four groups, 5 μm FFPE sections were stained with barcoded *in situ* hybridization probes targeting endogenous mRNA transcripts, together with CD31 antibody conjugated to Alexa Fluor 488 (Invitrogen, A-11015) to label endothelial cells, and Hoechst 33342 to mark nuclei. ROIs were selected based on vascular architecture, corresponding to EC_enriched (CD31⁺) and extravascular (CD31⁻, Hoechst 33342⁺) compartments. Expression barcodes for each ROI were photo-cleaved and collected independently for downstream sequencing. In total, 112 ROIs were profiled across four conditions (28 ROIs per condition). Normal BVOs included 18 EC_enriched and 10 extravascular ROIs; diabetic BVOs included 21 EC_enriched and 7 extravascular ROIs; KOLF2 and P2O6 BVOs each included 20 EC_enriched and 8 extravascular ROIs.

Since this is the first study that combined GeoMx data with a scRNA-seq dataset, we implemented a complete R workflow that is able to perform all analysis steps, overcoming data object limitations and package conflicts. The code is made publicly available at: https://github.com/Cardiovascular-Bioinformatics/Microangiopathy_Pericytes

#### Data Import and Probe Annotation

Raw DSP output files, including digital count files (.dcc), probe kit configuration files (.pkc), and ROI annotation spreadsheets, were imported using the *GeomxTools (3.10.0) and GeoMxWorkflows (1.12.0)* R packages. .dcc and .pkc files were loaded using readNanoStringGeoMxSet, generating a NanoStringGeoMxSet object containing raw counts, probe metadata, and ROI-level annotations.

ROI identifiers were extracted from .dcc filenames, and a curated ROI-to-tissue mapping table was used to assign each ROI to its corresponding BVO donor. Tissue IDs were stored in the phenotype data and used for downstream stratification and mixed-model analysis.

Probe metadata were extracted from PKC files to identify assay modules (WTA v1.0). Module names were used for module-specific QC and limit-of-quantification (LOQ) calculations.

#### Segment-Level Quality Control

Quality control (QC) was performed following NanoString DSP recommendations. QC metrics included sequencing depth (minSegmentReads = 100), trimming (percentTrimmed = 30) and stitching (percentStitched = 30) rates, alignment rate (percentAligned = 30), sequencing saturation (percentSaturation = 50), negative-control counts (minNegativeCount = 1, maxNTCCount = 100000), nuclei counts (minNuclei = 1), and ROI area (minArea = 50). QC flags were generated using setSegmentQCFlags. Segments with no QC flags were classified as PASS and retained; segments with one or more flags were excluded from downstream analysis.

#### Negative-Control Statistics and LOQ Calculation

Negative-control probes were extracted using the negative control subset, and geometric means and geometric standard deviations were computed per module. LOQ values were calculated for each segment using the NanoString-recommended formula:

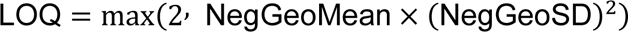

LOQ values were stored in the phenotype data and used to determine gene detectability.

#### Gene-Level Count Generation and Detectability

Probe-level counts were collapsed to gene-level expression using aggregateCounts. Gene detectability was assessed by comparing expression values to module-specific LOQ thresholds. A detectability matrix was generated using esApply, indicating whether each gene was detected (expression > LOQ) in each segment. Segment-level gene detection rates were computed as the proportion of genes detected above LOQ, and segments with <1% gene detection were removed.

#### Gene Filtering

Gene-level detection rates were computed as the proportion of segments in which each gene exceeded LOQ. Genes detected in at least 1% of segments were retained, while negative-control probes were preserved regardless of detection rate. This filtering step removed low-information genes and produced a refined gene set for downstream analysis.

#### Normalisation

Q3 normalisation was applied to normalize the expression of each segment to a common 75th percentile and served as the primary normalisation method for downstream analyses.

#### High-Variance Gene Analysis

The coefficient of variation (CV) was computed for each gene using log_2_-transformed Q3-normalised counts. Genes with the highest CV values were selected for high-variance clustering and heatmap visualisation to explore transcriptional heterogeneity across segments.

#### Differential Expression Analysis

Differential expression (DE) analysis was performed separately for endothelial-enriched and extravascular ROIs using the *limma (3.62.2)* framework.

For each region, areas of interest (ROIs) were subset by spatial class and biological condition (Normal vs Diabetic). Log_2_-transformed Q3-normalised counts were used as input. Labels (Normal vs Diabetic) were modelled as fixed effects. TissueID was included as a random blocking factor using duplicateCorrelation to account for repeated ROIs. Linear models were fit using lmFit and Empirical Bayes moderation (eBayes) was used to stabilise variance estimates.

### Transcription Factor and Pathway Activity Inference in Spatial Transcriptomics

TF and pathway activity inference for the GeoMx DSP dataset was performed using the same *decoupleR* workflow applied to the scRNA-seq data. Log_2_-transformed Q3-normalised gene expression values (log_q_norm) were extracted from the GeoMxSet object and used as input matrices. The CollecTRI network was used as the prior regulatory resource, and TF activity scores were computed using run_ulm with identical parameters (minsize = 5).

TF activity scores were generated for each ROI segment and stored as matrices for downstream visualisation. Segment-level TF activity was compared across endothelial-enriched and extravascular regions and between Normal and Diabetic BVOs. High-variance TFs were identified using the standard deviation of mean activity values across segments, and TF activity heatmaps were generated to highlight region-specific regulatory programs. Pathway activity inference using PROGENy was performed in parallel.

### Deconvolution of Spatial RNA-seq using integrated BVO scRNA-seq data

Deconvolution of spatial RNA-seq data was performed using the integrated BVO single-cell data. To perform this step, we tested three different workflows: RCTD (spacexr package, 2.2.1)^27^, Spotlight (1.10.0) and SpatialDecon (1.16.0). However, RCTD was selected due to its ability to attribute the expression at a single location to more than 5 types of cells and not only identify the predominant cell type per location. RCTD coefficients were then scaled to sum to 100% for each sample. Several iterations of deconvolution were applied for all cell clusters, as well as for all cell clusters splitting pericytes into i) functional and non-functional and ii) proliferative and non-proliferative.

### Protein Regulatory Network Reconstruction

Protein regulatory network reconstruction was performed using the directional regulatory network reconstruction with adaptive partitioning (DiRec-AP) pipeline with 100 bootstrap iterations, a method that combined Conditional Mutual Information with adaptive partitioning (Aracne-AP)^28^ to reconstruct the protein regulatory network with the SIREN tool^29^ to classify connections into activation or inhibition ones (available at https://github.com/Cardiovascular-Bioinformatics/Direc-AP). This method was applied separately to the endothelial-enriched regions and the extravascular regions of the BVO spatial RNAseq to reconstruct networks which are specific for each region, taking into consideration the different cellular composition. The produced networks were visualized using the Cytoscape tool.

### Diagnostic and Prognostic Potential of BVO markers revealed from Spatial Transcriptomics Data using UKB and AoU cohorts

The association of ST-derived markers of microvascular dysfunction with the diagnosis of microvascular dysfunction complications in diabetic patients and the prognosis of cardiovascular and HF outcomes were studied using the OLINK proteomics data from plasma samples of the UKB and AoU.

Time-to-event associations with incident CVD and HF were assessed using Cox proportional hazards (CoxPH) regression in a CVD-free subpopulation. Cross-sectional associations were assessed using multivariable linear regression with HC3 heteroskedasticity-robust standard errors. All analyses were corrected for age and sex and Benjamini Hochberg was applied for multiple testing corrections. Diabetes, CVD and HF status and endpoint definitions were obtained from Oexner et al. (2025)^30^. Hazard ratios (HRs) and 95% confidence intervals (CIs) were estimated for each predictor, and model assumptions were assessed where appropriate.

Nephropathy / Kidney Disease status was inferred from the UKB by checking the ICD-10 codes in inpatient hospital records: Glomerular disorders in diseases classified elsewhere (N08), Chronic kidney disease (CKD) (N18), Unspecified kidney failure (N19), Diabetes with kidney complications (diabetic nephropathy) (E10.2 / E11.2) and the ICD-9 codes: CKD (585), Renal failure, unspecified (586). Retinopathy status was inferred by checking the ICD-10 codes: Diabetic retinopathy (H36.0) and Other retinal disorders (H35.0-H35.9) and the ICD-9 code diabetic retinopathy / macular edema (362.0x). ICD codes were also used to classify patients into T1D, T2D and non-diabetics, with T1D patients being the ones with ICD-10 diagnosis of Insulin-dependent diabetes mellitus(T1D) (E10.0-E10.9) or ICD-9 diagnosis of Diabetes mellitus, type I (IDDM) manifestations (250.x1 and 250.x3) and T2D being the ones with ICD-10 diagnosis of Type 2 diabetes mellitus (E11.0-E11.9) or ICD-9 diagnosis of Type II diabetes mellitus (250.x0, 250.x2). T1D and T2D status were ascertained at baseline using UK Biobank (UKB) and AoU data; however, the timing of disease onset before baseline recruitment was not reliably measured, precluding estimation of diabetes duration.

Due to reduced sample numbers, for the AoU, when performing associations with diagnostic status, we considered diagnosis not only at baseline but also at the follow-up period.

### Studying LoF variants in FAM162B using the AoU cohort

LoF Variant Analysis was conducted on the research analysis platform of the AoU study (Supplemental Table S4). Pre-analyzed AoU Whole-genome sequencing (WGS) data were used, and variants were functionally annotated using ANNOVAR^31^ and filtered to retain rare exonic and splice-site variants with a minor allele frequency ≤0.001. Gene-level carrier datasets were then generated for downstream baseline association, survival and association with eGFR measurements. Diabetes mellitus, nephropathy, HF and CVD endpoints as described in the UK Biobank section. Endpoints with fewer than 20 carriers, such as type-1 diabetes mellitus and retinopathy, were excluded from further analysis. The association of LoF variants with outcomes was assessed using COX Proportional Hazards (COX-PH) models with correction for age and sex and the comparison for eGFR levels was performed using the multivariable linear regression with HC3 heteroskedasticity-robust standard errors and correcting for age and sex effects.

### Proteomic Analysis of the BVOs

Proteomic analysis of KOLF2 iPS cell-derived BVOs was performed at the King’s Smart Trials Hub Facility, as described previously by Pooni et al^14^. Briefly, protein samples were reduced with dithiothreitol, alkylated with iodoacetamide, and digested overnight with trypsin. Peptides were analysed using an Orbitrap Astral mass spectrometer coupled to a Vanquish Neo nanoLC system (Thermo Fisher Scientific) using a nano-flow data-independent acquisition approach. A total of 400 ng of peptides per sample was loaded onto a C18 nanoLC column and separated using a 60-min liquid chromatography method. Precursor spectra were acquired using the Orbitrap analyser, while fragment ion spectra were acquired using the Astral analyser following higher-energy collisional dissociation. Sample acquisition was randomised, and blank injections were included after every three runs to minimise carryover. System suitability was assessed using a HeLa digest quality-control standard.

### Proteomics Data Analysis

Raw data-independent acquisition mass spectrometry files from the diabetic BVO proteomes were processed using the DIA_SpecLib_Quant workflow in FragPipe (version 23.0). The workflow comprised MSFragger-DIA (version 4.2) for database searching, MSBooster (version 1.3.9) for deep-learning-based scoring, Percolator (version 3.7.1) for rescoring, ProteinProphet for protein inference, Philosopher (version 5.1.1) for false discovery rate (FDR) filtering, EasyPQP (version 0.1.52) for spectral library generation, and DIA-NN (version 1.8.2 Beta 8) for peptide and protein quantification using the resulting spectral library and the Robust LC (high precision) strategy. Database searches were performed against the UniProt/Swiss-Prot human protein database (version 2025_06; 20,326 proteins). Trypsin was specified as the proteolytic enzyme, allowing a maximum of two missed cleavages. Carbamidomethylation of cysteine was specified as a fixed modification, while methionine oxidation was included as a variable modification. Precursor and fragment mass tolerances were set to 10 ppm and 20 ppm, respectively, with mass calibration and parameter optimisation enabled. Identifications were filtered at 1% FDR at all levels. Protein expression data were normalised using DIA-NN’s default normalisation, followed by filtering to retain samples with <80% missing values and proteins with <30% missing values. Remaining missing values were imputed using KNN imputation, with k set to the number of samples in the smaller phenotype group minus one. Protein abundances were log2-transformed before downstream analyses.

Differential expression analyses of mass spectrometry-based proteomics data were performed using the limma package with eBayes moderation. Nominal p-values were adjusted for multiple testing using the Benjamini-Hochberg method^32^. Given the limited sample size, candidate differentially expressed proteins (DEPs) were defined using a nominal p < 0.05 and an absolute log2 fold change > 0.5 to exploratory analysis.

Protein regulatory networks were reconstructed using the directional regulatory network reconstruction with adaptive partitioning (DiRec-AP) pipeline with 100 bootstrap iterations. DiRec-AP combines conditional mutual information with adaptive partitioning (ARACNe-AP) to reconstruct regulatory networks and uses SIREN to classify interactions as activation or inhibition (available at https://github.com/Cardiovascular-Bioinformatics/Direc-AP). Significant directional interactions were defined using a Benjamini-Hochberg adjusted p-value threshold of 0.05. Directional regulatory networks were reconstructed separately for the endothelial-enriched and extravascular regions of the complete BVO spatial transcriptomics dataset, using either transcription factors or marker genes as source nodes.

Pathway and functional enrichment analyses of first-level downstream targets from inferred networks were performed using DAVID v6.8 with Gene Ontology, KEGG, and Reactome annotations. Significantly enriched terms were defined using a Benjamini-Hochberg adjusted p-value threshold of 0.05.

Volcano plots and enrichment dot plots were generated using the ggplot package within the R programming environment (version 4.4.2). Network visualisations were performed using Cytoscape (version 3.10.4).

## Results

### A single-cell atlas of BVOs resolves multiple pericyte states

We wanted to introduce a new paradigm in which BVOs serve as a preclinical model of the human microvasculature. We employ a BVO diabetic model and a multi-omics approach that integrates analysis of BVO scRNA-seq, ST and proteomic analyses to provide an atlas of key mediators of diabetic microangiopathy. These targets are then interrogated in the clinical setting using the UKB and AoU cohorts and human tissue scRNA-seq datasets (Figure 1A).

**Figure 1.**
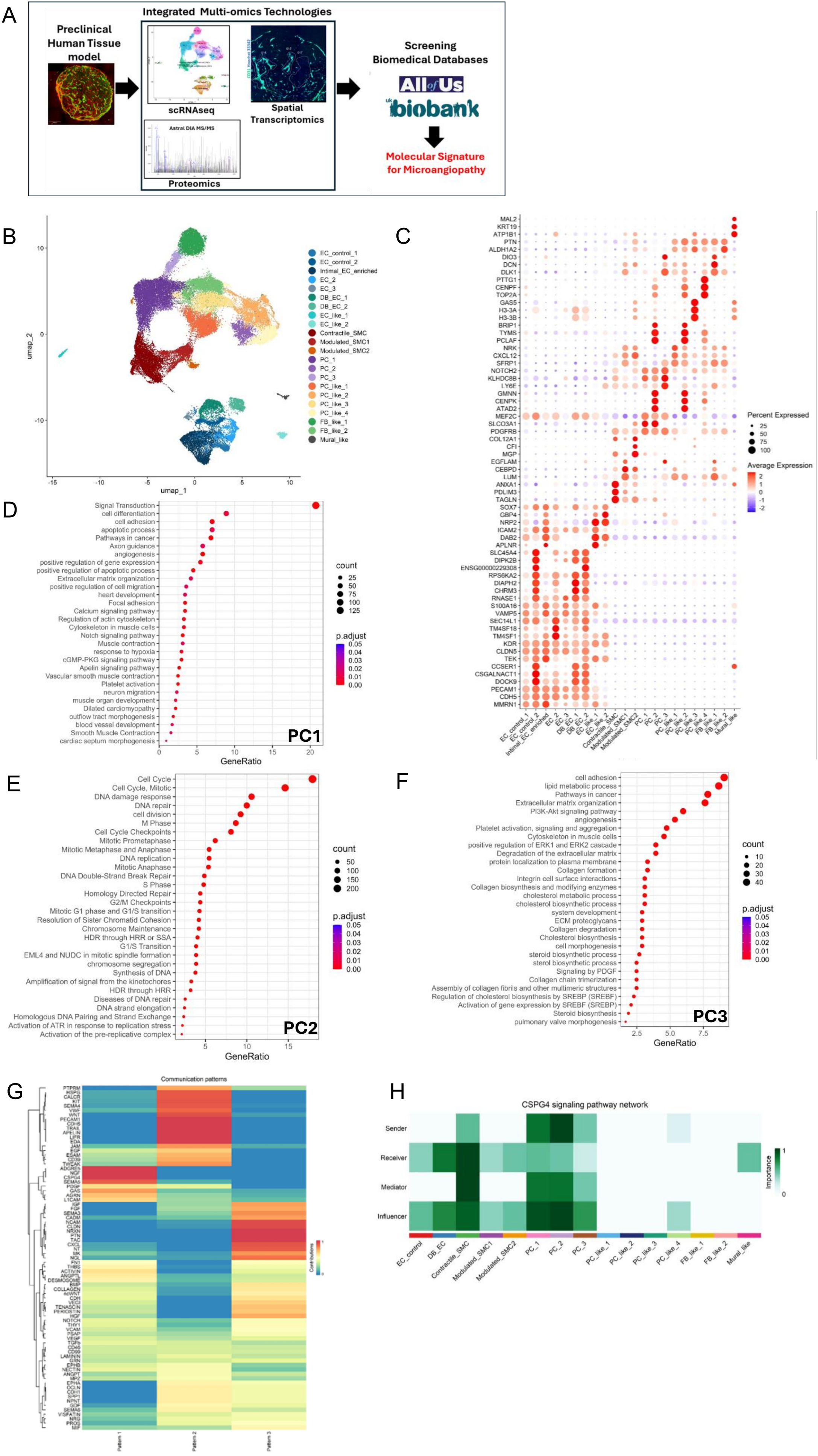
Integrated single-cell transcriptomic landscape and functional analyses of BVOs. **A.** Overall workflow of the study **B.** UMAP representation of the integrated single-cell RNA-seq dataset from Nikolova and Naderi-Meshkin BVOs. Harmony-corrected embeddings (dims 1–30) were used for neighbour graph construction and clustering. Each point represents a single cell; colours denote cluster identity. **C.** Dot plot showing the top three differentially expressed genes (DEGs) for each cluster. DEGs were identified using Seurat’s *FindAllMarkers* (adjusted *p* ≤ 0.05). Dot size indicates the percentage of cells expressing each gene, and colour intensity reflects scaled expression. **D–F.** Pathway enrichment analyses for clusters PC1, PC2, and PC3. DEGs (adjusted *p* ≤ 0.05) were submitted to DAVID for GO/REACTOME/KEGG enrichment. Dot plots display enriched pathways ranked by GeneRatio; dot size corresponds to gene count per term, and colour intensity reflects adjusted *p*-value (*Q*-value). **G.** Outgoing communication pattern displayed alongside gene-level contribution scores. Each row represents a signalling pathway and each column a ligand or receptor gene contributing to outgoing signalling. **H.** CellChat signalling role heatmap for CSPG4. Sender, receiver, mediator, and influencer roles were computed for each pathway, quantifying the functional involvement of individual clusters. Colour intensity reflects CellChat-derived role scores.

To obtain a detailed characterization of the cellular composition of BVOs, we integrated publicly available BVO scRNA-seq datasets^16,17^ implementing a scRNA-seq atlas of human BVOs. Cell clustering resulted in 22 molecularly distinct clusters, with the major vascular cell types, including ECs, PCs, Smooth muscle cells (SMCs) and vascular cell intermediates (EC-like, PC-like, Mural-like) clusters (Figure 1B). Analysis of the top differentially expressed genes in each cluster indicated that EC clusters are defined by high expression of well-established marker genes, while top expressed genes in mural cells displayed a more distinct pattern of expression in each cluster (Figure 1C). Gene Ontology, REACTOME and KEGG pathway enrichment analyses pointed to increased expression of angiogenic regulators related to ECM deposition, cell adhesion, and vascular cell contraction in PC1 cluster; cell cycle and proliferation terms were enriched in PC2 cluster and lipid metabolism, and ECM deposition were predominant in PC3 cluster (Figure 1 D-F).

TF activity analysis revealed a regulatory network that controls distinct transcriptional programmes in EC and PC clusters, with GATA2 and ERG displaying high expression and activity in EC clusters, while ZBTB4 and E2F4 showed increased activity in mural clusters but dispersed expression in all clusters (Supplemental Figure 1A, 1B). Pathway activity analysis in all clusters highlighted differential activation of signalling cascades in specific clusters, e.g. VEGF in ECs, TGF-β in SMC clusters (Supplemental Figure 1C, 1D).

Furthermore, cell-cell interactions based on the expression of ligand-receptor pairs were interrogated using CellChat. In this study, we focused on pericytes; therefore, EC clusters were grouped as EC_control and DB_EC based on their enrichment in cells coming from control or diabetic cells (Supplemental Figure 2A). Different patterns of cellular crosstalk were detected between the cell clusters (Figure 1G, Supplemental Figure 2B). Of particular interest was the strong CSPG4 signalling that was initiated by PC1-PC3 and mediated interaction with EC clusters and SMCs (Figure 1H) and CD46 signalling initiated by EC clusters and targeting PC clusters and Contractile SMCs (Supplemental Figure 2C). Additionally, NGF signalling that initiated by PC1 and PC2 was directed to contractile SMC and PC3 clusters, while HGF signaling derived from PC3 and other mural clusters was exclusively received by EC clusters (Supplemental Figure 2D, 2E).

To study mural cell differentiation dynamics, we performed pseudotime analysis with Monocle3^21^, using PC_like_4 cells as the root (Figure 2A). Ordering clusters by pseudotime placed PC_like_4, PC_2 and PC_like_2 at the earliest stages. PC_like_1, PC_like_3, FB_like_2 and the modulated SMC populations occupied intermediate positions, and PC_1, contractile SMCs, PC_3 and FB_like_1 occupied the latest positions (Figure 2B). Trajectory-dependent genes were grouped into three expression modules with distinct temporal profiles (Figure 2C). These included a large module (VCAN, SPARC, IGFBP7, LGALS1, LGALS3, CTSZ, SLC7A5) that was progressively upregulated along pseudotime and was mostly expressed in SMCs. Mid-stage markers (HSD11B2, MMP9, TPPP3, FAM162B) were restricted to discrete subsets of mural cells (Figure 2D). Late-stage markers (RALB, VCAN, LIMCH1, PRKD2) were broadly expressed across the mural compartment (Figure 2E). Independent lineage inference with Slingshot^26^ resolved five trajectories with PC_like_4 as a common origin (Figure 2F). Two terminated in FB_like_1, either via PC_2, PC_like_1, PC_1 and PC_3 or via PC_like_3 and FB_like_2. One led to contractile SMCs through Modulated_SMC1, and two further branches extended towards PC_3 and PC_1. Each lineage captured 15.7–24.9% of cells, suggesting that mural cells follow several differentiation routes of similar frequency rather than one dominant path.

**Figure 2.**
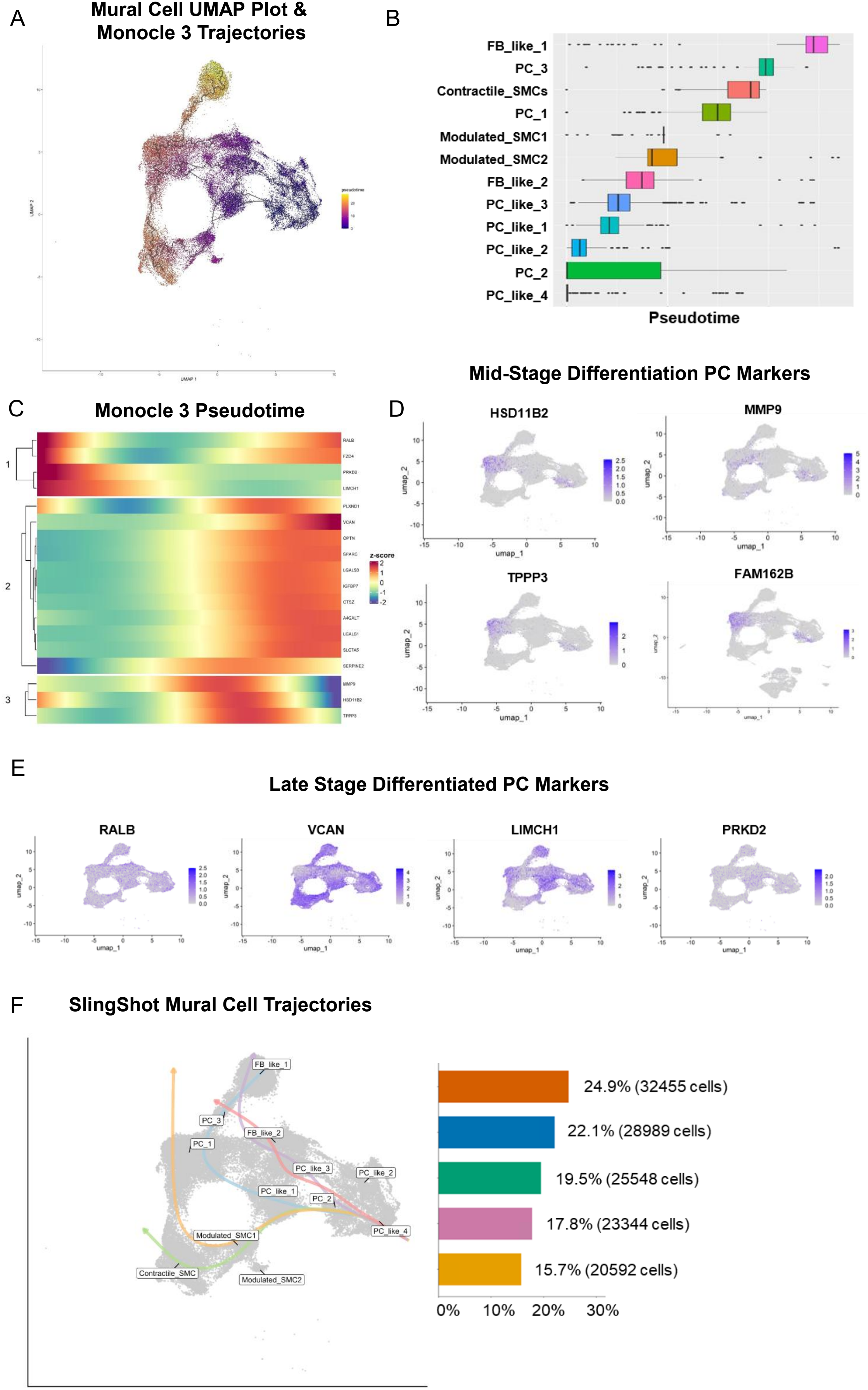
Pseudotime-based trajectory and gene module dynamics in BVOs. **A.** Monocle 3 pseudotime trajectory of BVO single-cell transcriptomes. UMAP embedding of the integrated BVO scRNA-seq dataset coloured by pseudotime, illustrating the inferred transcriptional progression across cell populations. Early pseudotime values (purple) correspond to mural cell progenitors, while later pseudotime values (yellow) reflect more differentiated transcriptional states. The trajectory graph was learned using Monocle 3 and overlaid on the UMAP structure derived from Seurat. **B.** Distribution of pseudotime values across cell populations. Boxplots showing the spread, median, and variability of pseudotime across annotated BVO cell clusters. Each box represents the distribution of pseudotime values within a cluster, with individual points indicating single-cell measurements. Colours distinguish clusters for visual clarity. **C.** Heatmap of pseudotime-associated genes of interest. Colours represent z-score-scaled expression values, with red indicating higher expression and blue indicating lower expression across cells. **D.** Feature plots from the integrated scRNA-seq dataset showing expression of HSD11B2, MMP9, TPPP3, and FAM162B, highlighting their enrichment within pericyte-associated populations. **E.** Feature plots showing expression of late-stage mural cell-associated genes in the integrated scRNA-seq dataset, illustrating transcriptional transitions across the pericyte lineage. **F.** Trajectories of mural cells in scRNAseq atlas of BVOs inferred using Slingshot, ranked based on frequency of occurrence.

### Spatial Transcriptomics reveals that PC1 and PC2 localize on microvessels

Maintaining EC-PC structural interactions is critical for microvascular integrity. In diabetes, reduced pericyte coverage in capillaries represents an early event in diabetic microangiopathy that leads to vessel regression and rarefaction^4,33^. To obtain novel insights into the mechanisms involved and identify the specific clusters of pericytes that interact with the ECs on the microvessels and safeguard vascular homeostasis, we performed ST analysis on BVOs, using the GeoMx platform.

Two models of microvascular dysfunction, diabetic media treatment^14^ and metabolic rewiring through glycolysis inhibition^13^ were assessed. A total of 60 BVOs derived from 3 independent differentiation experiments for each group were Formalin-Fixed and Paraffin-Embedded (FFPE). A 5 μm FFPE section was subsequently stained with profiling reagents, CD31 antibody as a morphology marker of ECs and Hoechst as a marker of the nuclei. Endothelial-enriched regions of interest (EC_enriched ROIs, CD31^+^) representing microvessels and extravascular regions that harbour the pericyte dropouts (Extra_ROIs, CD31⁻, Hoechst 33342⁺) were selected. Expression barcodes for each ROI were photo-cleaved (Areas of Illumination, AOIs) and collected independently for downstream sequencing (Figure 3A). Here, for simplicity, we use the term ROI only.

**Figure 3.**
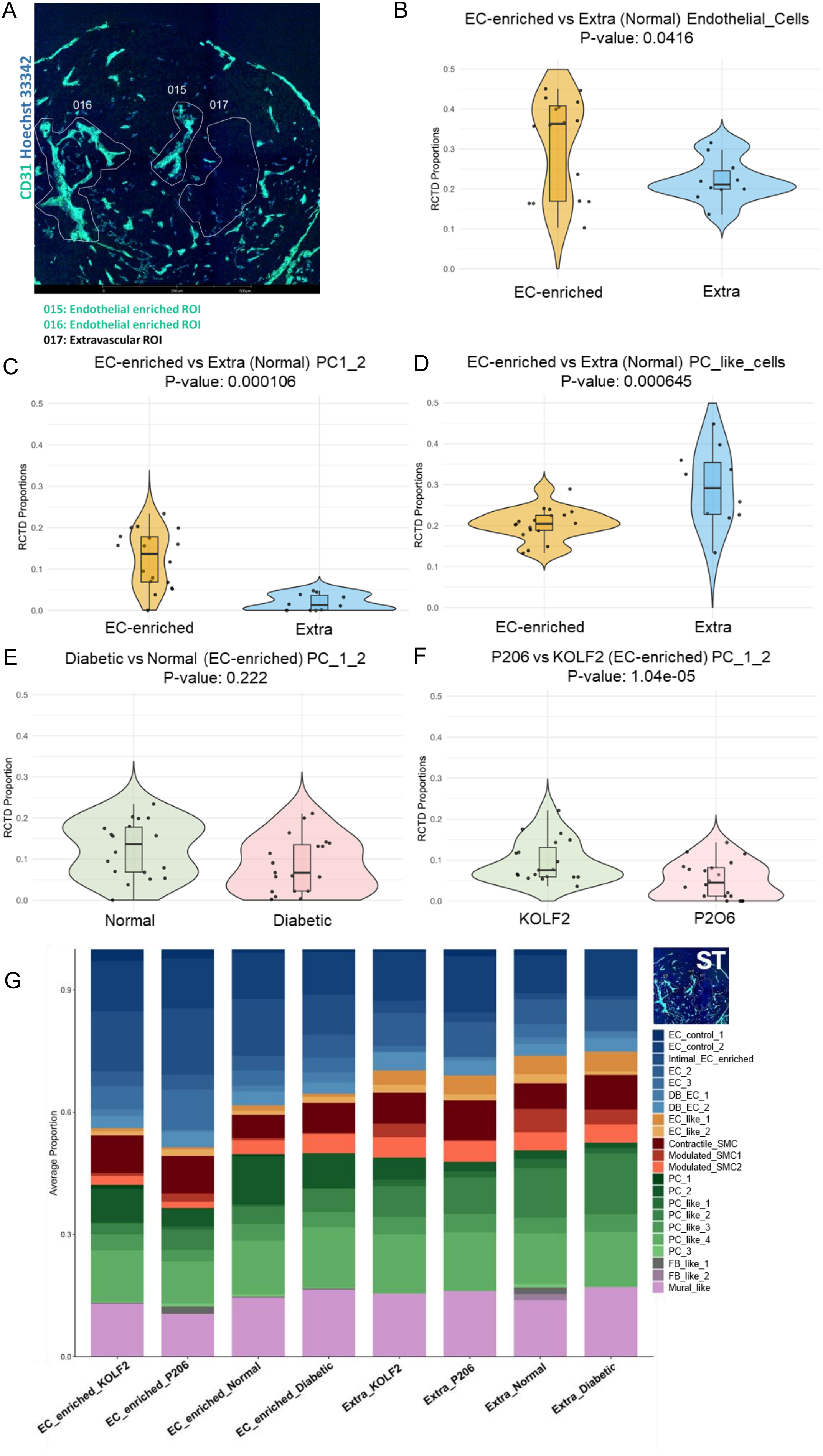
Spatial deconvolution places PC1 and PC2 pericytes on BVO microvessels. **A.** Representative GeoMx DSP image of a BVO section stained for CD31 (cyan) and Hoechst 33342 (nuclei, blue). It shows regions of interest (ROIs) selected for endothelial-enriched (EC_enriched; 015, 016) and extravascular (Extra; 017) profiling. Probe barcodes were released from each area of illumination (ROI) by UV photocleavage, then collected and sequenced. **B-D.** Cell-type proportions in Normal BVOs, comparing EC_enriched ROIs (n = 18) and Extra_ROIs (n = 10). Proportions were estimated by RCTD deconvolution of GeoMx whole-transcriptome data, using the integrated BVO scRNA-seq atlas as reference. B. Endothelial cells. C. PC1 and PC2 pericytes combined. D. PC-like clusters (PC_like_1–4) combined. **E.** PC1+PC2 proportions in EC_enriched ROIs of Normal (n = 18) versus Diabetic (n = 21) BVOs after 7 days of diabetic media treatment. **F.** PC1+PC2 proportions in EC_enriched ROIs of PFKFB3-knockout (P206) versus isogenic control (KOLF2) BVOs. **G.** Mean RCTD-estimated composition of all 22 scRNA-seq clusters in EC_enriched and Extra_ROIs of KOLF2, P206, Normal and Diabetic BVOs. In B:-F Violins show the distribution of values and boxes show the median and interquartile range (IQR); whiskers extend to [1.5 × IQR]. P-values are from limma empirical Bayes moderated t-tests, adjusted with the Benjamini–Hochberg (BH) method.

Deconvolution of spatial RNA-seq data was performed using the RCTD pipeline and the integrated BVO single-cell data as reference. As expected, the EC_enriched ROIs demonstrated an increased presence of ECs compared to the Extra_ROIs (Figure 3B). Interestingly, in EC_enriched ROIs, an increase in PC1 and PC2 pericyte clusters was observed (Figure 3C), while in Extra_ROIs a highly significant increase in PC-like clusters was detected (Figure 3D). The PC-like clusters represent diverse features of mesenchymal and ECM deposition and transition states of pericytes (PC-like-1 and PC-like-3) or proliferative cells (PC-like-2, PC-like-4), demonstrating a distinct expression profile from PC clusters 1-3 (Supplemental Figure 3).

We then mapped the spatial distribution of PCs in the dysfunctional microvasculature in our two models, BVOs treated with diabetic media for 7 days^14^ and PFKFB3 genetic silencing^13^. A reduction in PC1 and PC2 pericyte clusters in the EC_enriched ROIs of diabetic and PFKFB3-knockout BVOs (P206)^13^ was observed compared to the control EC_enriched ROIs (Figure 3E, 3F), with the reduction in P206 being statistically significant. A detailed niche composition across both models is shown in Figure 3G.

### Defining the functional PCs

Comparing the gene expression profiles of diabetic versus normal EC_enriched and Extra-ROIs revealed a panel of differentially expressed genes (DEGs) in the diabetic tissue (Figure 4A, Supplemental Figure 4). Interestingly, several of the ST targets were also identified as differentially expressed proteins (DEPs) in the bulk proteomic analysis of diabetic versus normal BVOs and validated in the qPCR screening of whole BVOs (Supplemental Figure 4). There were, however, some notable exceptions, e.g. IGFBP6, IL19, LAIR2, Lep, OXT that emerged from the ST datasets but were either non-significant or undetectable in the bulk qPCR validation.

**Figure 4.**
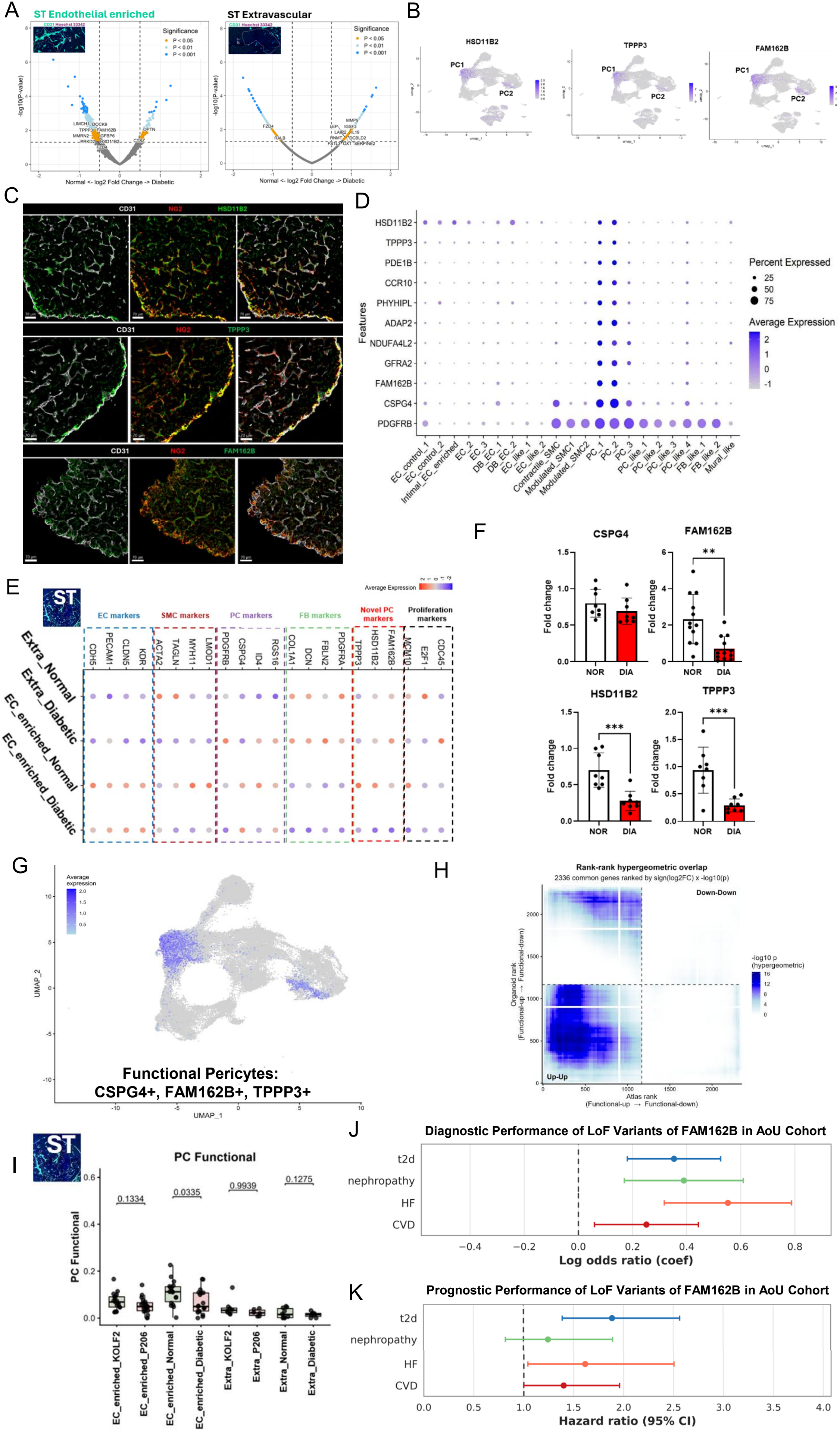
A functional pericyte signature on BVO microvessels is reduced under diabetic conditions. **A.** Volcano plots of differential expression between Diabetic and Normal BVOs in EC_enriched ROIs (left) and Extra_ ROIs (right). Analysis used limma with empirical Bayes moderation, with TissueID as a blocking factor. Dashed lines mark |log2FC| = 0.5 and P = 0.05. Coloured points are genes with |log2FC| > 0.5 and P < 0.05 (orange), P < 0.01 (light blue) or P < 0.001 (dark blue). Grey points are not significant or have |log2FC| ≤ 0.5. Labelled genes are also dysregulated in BVO proteomics or validated by qPCR (Supplemental Figure 4). Insets show representative ROIs. **B.** UMAP feature plots of HSD11B2, TPPP3 and FAM162B in the integrated BVO scRNA-seq atlas, showing preferential expression in PC1 and PC2. **C.** Confocal immunofluorescence of BVO sections stained for CD31 (white), NG2 (red) and HSD11B2, TPPP3 or FAM162B (green). Overlap of NG2 with each candidate marker (yellow) is visible along CD31^+^ microvessels. Bar scales 70μm. **D.** Dot plot across all clusters of the top genes shared by PC1 and PC2 (HSD11B2, TPPP3, PDE1B, CCR10, PHYHIPL, ADAP2, NDUFA4L2, GFRA2, FAM162B), with the canonical mural markers CSPG4 and PDGFRB. Dot size shows the percentage of cells expressing each gene; colour shows scaled average expression. **E.** Expression of marker panels in EC_enriched ROIs and Extra_ROIs of Normal and Diabetic BVOs. Panels cover EC (CDH5, PECAM1, CLDN5, KDR), SMC (ACTA2, TAGLN, MYH11, LMOD1), PC (PDGFRB, CSPG4, ID4, RGS16), fibroblast (COL1A1, DCN, FBLN2, PDGFRA), novel PC (TPPP3, HSD11B2, FAM162B) and proliferation (MCM10, E2F1, CDC45) markers. Colour shows scaled average expression. All genes were detected in all ROIs, so dot size is constant. **F.** Gene expression of CSPG4, FAM162B, HSD11B2 and TPPP3 in Normal (NOR) versus Diabetic (DIA) BVOs as assessed by qPCR. Values are normalised to TUBB4B. Bars show mean ± [SD]. Unpaired ttest; **P ≤ 0.01, ***P ≤ 0.001. **G.** UMAP of cells co-expressing CSPG4, FAM162B and TPPP3, defined as functional pericytes, which lie within PC1 and PC2. Colour shows the average expression of the three genes. **H.** Rank–rank hypergeometric overlap of the 2,336 genes common to both datasets shows over 90% agreement in directionality concordance. Genes were ranked by sign(log2FC) × –log10(P), from functional-up to functional-down. Colour shows –log10 hypergeometric P; overlap is concentrated in the Up–Up quadrant. **I.** RCTD-estimated proportion of functional pericytes in EC_enriched ROIs and Extra_ROIs of KOLF2, P206, Normal and Diabetic BVOs. Boxes and dots are as in Figure 3; P values are from limma empirical Bayes tests, BH-adjusted. **J.** AoU validation of FAM162B LoF variant diagnostic potential for microvascular dysfunction complications. Baseline associations between loss-of-function (LoF) variants of FAM162B carrier status and microvascular dysfunction-related diseases at study entry corrected for age and sex. Forest plots show odds ratios (ORs) with 95% confidence intervals (CIs) for type 2 diabetes mellitus (t2d), nephropathy, Heart Failure (HF) and cardiovascular disease (CVD) among FAM162B variant carriers versus non-carriers. Diseases with fewer than 20 carriers (eg retinopathy and type 1 diabetes mellitus) were excluded from the analysis. **K.** AoU validation of FAM162B LoF variant prognostic potential for microvascular dysfunction complications. Prospective association of FAM162B variants with incident t2d, nephropathy, HF and CVD. Hazard ratios (HRs) and 95% CIs are shown age- and sex-adjusted Cox proportional hazards models. Diseases with fewer than 20 carriers (e.g. retinopathy and type 1 diabetes mellitus) were excluded from the analysis.

Of particular interest among the downregulated targets in the EC_enriched diabetic ROIs were HSD11B2, TPPP3, and FAM162B. In the UMAP plot of the integrated BVO scRNAseq dataset, these three targets were preferentially expressed at high levels in PC1 and PC2 clusters (Figure 4B). Immunofluorescence staining of BVOs revealed that NG2^+^ (encoded by the CSPG4 gene) PCs detected in direct contact with ECs on the BVO microvessels were also HSD11B2^+^, TPPP3^+^, FAM162B^+^ (Figure 4C). Furthermore, extensive similarities in the PC1 and PC2 top gene expression profiles were detected (Figure 4D). Profiling of vascular cell markers in the ST groups indicated a downregulation of these novel PC markers (HSD11B2, TPPP3, FAM162B) in the diabetic EC_enriched ROIs (Figure 4E), in line with the reduced pericyte coverage observed in the diabetic microvessels in clinical specimens. Decreased expression of the novel PC markers in diabetic BVOs was also detected in the proteomic dataset (Supplemental Figure 4) and further validated by qPCR in whole BVOs (Figure 4F).

Based on the integration of the ST data with the BVO scRNAseq dataset, the CSPG4^+^FAM162B^+^TPPP3^+^ PC subset was labeled as functional PCs, as they are a subcluster of PC1 and PC2 that reside on the microvessels and are in direct contact with ECs (Figure 4G). Furthermore, CellChat on the scRNAseq analysis grouping of functional and non-functional PCs indicated that CSPG4 signalling mediates the interaction of functional PCs with EC clusters, CD46 facilitates the crosstalk of EC clusters with functional PCs and contractile SMCs, while the NGF pathway regulates functional PC interactions with all other mural cells (Supplemental Figure 5A-C). Pathway enrichment analysis indicated that the functional PC subset is associated with vascular development and metabolism (Supplemental Figure 5D).

### Diabetic conditions downregulate the functional PC programme

Defining the key characteristics of the functional PCs is a critical step in understanding the regulatory mechanisms of microvascular integrity and the dysregulated signalling pathways in microangiopathy. BVOs are an iPS-derived human tissue model^8^ and thus, it is important to confirm these findings in adult human tissue specimens. To this end, we interrogated the integrated cerebrovascular cell atlas^34^ that provides a comprehensive molecular classification of vascular cell populations in the adult human brain. An enrichment in CSGP4^+^TPPP3^+^FAM162B^+^ cells in the ‘transport’ PC subset^11^, previously reported to bind directly to the capillary ECs, was observed (Supplemental Figure 6A-6D). Intriguingly, 93.8% of the BVO functional PC signature changes in the same direction in the human cerebrovascular atlas (n= 1,263 genes significant in both), with 63.8% of the genes significant with concordant direction. The rank-rank hypergeometric overlap algorithm confirmed that concordance is driven by upregulated genes in functional PCs (Figure 4H, Supplemental Figure 5E). Furthermore, when combining snRNA-seq gene expression data and snATAC-seq data for chromatin accessibility from coronary artery samples of Turner et al (2022)^35^, we confirmed the activity of PC markers in the PC cluster and the specificity of FAM162B (Supplemental Figure 6E-H). Finally, using data from the scRNAseq atlas of human heart failure with preserved ejection fraction patients^36^, we showed that CSPG4, TPPP3 and FAM162B are predominantly expressed in PCs (Supplemental Figure 6I). The validation of the BVO findings in adult human tissue supports the value of BVOs as a preclinical model of the human microvasculature.

In the scRNA-seq BVO dataset, functional PCs accounted for 11.8% of cells in control BVOs but only 1.68% of cells in diabetic BVOs. Spatial deconvolution and vascular niche composition also supported the depletion of functional PCs in diabetes. Consistent with these findings, functional PCs were significantly reduced in EC_enriched Diabetic ROIs compared with EC_enriched Normal ROIs (Figure 4I). This was accompanied by a tendency for increased non-functional PCs in the EC_enriched Diabetic ROIs (Supplemental Figure 5F).

Using data from the AoU cohort, we further studied the effect of Loss-of-Function (LoFs) variants of FAM162B on diagnosis and prognosis of microvascular dysfunction disorders. As shown in Figure 4J, the presence of any LoF variant of FAM162B is significantly associated with the diagnosis of type 2 diabetes mellitus, nephropathy, HF and overall CVD after correcting for age and sex. When excluding CVD-positive cases and studying the prognostic potential of LoF variants of FAM162B correcting for age and sex, we revealed that loss of function of FAM162B is associated with increased risk for type 2 diabetes mellitus and HF (Figure 4K). Further analysis showed that carriers of LoF variants in FAM162B had lower values of eGFR (Log2FC: -0.274, p-value: 0.0355) (Supplemental Figure 5G).

### Proliferative PCs in the microvasculature

Proliferation is a predominant feature of the PC2 cluster as indicated by pathway enrichment analyses (Figure 1E), but high expression of proliferation markers is also evident in PC-like 2 and PC-like 4 clusters (Figure 5A, 5B). Notably, bulk qPCR validation of proliferation markers did not reveal any expression changes in diabetic and normal BVOs (Figure 5C). MCM10^+^E2F1^+^CDC45^+^ cells represent the proliferative fraction of PCs and are mainly derived from PC2 and PC-like 2 clusters (Figure 5B, 5D).

**Figure 5.**
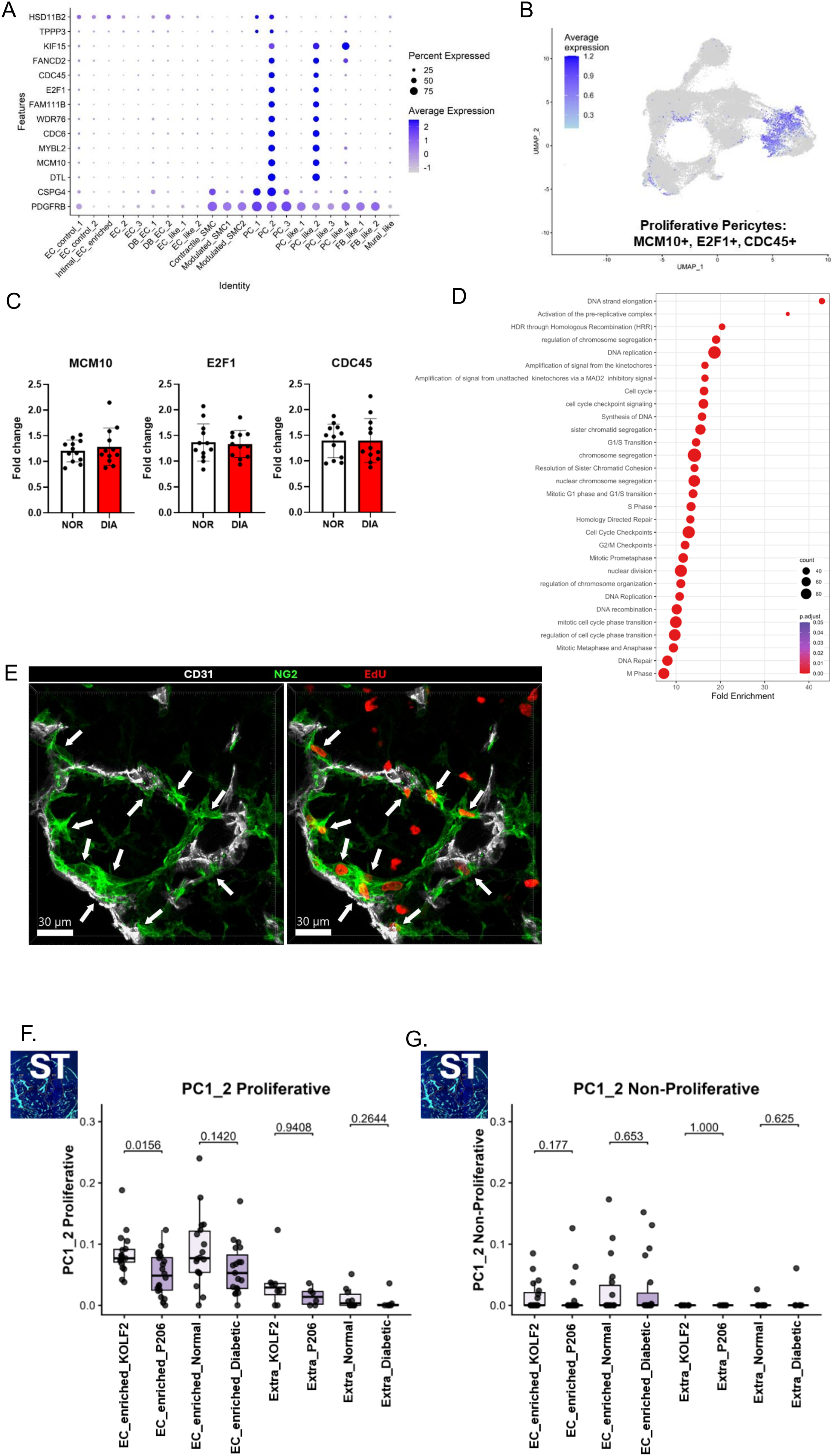
Proliferative pericytes in the BVO microvasculature. **A.** Dot plot across all clusters of PC2-enriched genes (KIF15, FANCD2, CDC45, E2F1, FAM111B, WDR76, CDC6, MYBL2, MCM10, DTL), with HSD11B2, TPPP3, CSPG4 and PDGFRB. Dot size shows the percentage of cells expressing each gene; colour shows scaled average expression. **B.** UMAP of MCM10+E2F1+CDC45+ proliferative pericytes in the integrated BVO scRNA-seq atlas. Colour shows the average expression of the three genes. **C.** Gene expression of MCM10, E2F1 and CDC45 in Normal (NOR) versus Diabetic (DIA) BVOs, as assessed by qPCR. Values were normalised to TUBB4B. Bars show mean ± [SD]; each dot is one BVO. No significant differences were detected. **D.** DAVID pathway enrichment (GO, Reactome, KEGG) of genes enriched in MCM10^+^E2F1^+^CDC45^+^ pericytes. Dot size shows the number of genes per term; colour shows BH-adjusted P. **E.** Confocal images of EdU-labelled BVOs (5 h pulse) stained for CD31 (white), NG2 (green) and EdU (red), acquired with a 60× oil-immersion objective. White arrows mark NG2^+^EdU^+^ pericytes along CD31^+^ microvessels. Scale bars, 30 µm. **F-G.** RCTD-estimated proportions of proliferative (F) and non-proliferative (G) PC1/PC2 cells in EC_enriched ROIs and Extra_ROIs of KOLF2, P206, Normal and Diabetic BVOs. Boxes and dots are as in Figure 3; P values are from limma empirical Bayes tests.

To determine whether the in silico findings on proliferation can be verified experimentally, we performed EdU labelling of BVOs. EdU is a nucleoside analog of thymidine that is incorporated into DNA during the S phase of the cell cycle, thus labelling proliferating cells. Immunofluorescence staining of EdU-labelled BVOs demonstrated the presence of proliferating NG2^+^ PCs on the EC microvessels, while proliferating cells that were negative for NG2 were also detected in the extravascular space (Figure 5E). Based on the number of MCM10^+^E2F1^+^CDC45^+^ proliferating PCs, a reduction was observed in the EC_enriched ROIs in the P206 model of microvascular dysfunction (Figure 5F). A trend for decreased proliferative PCs was also detected in EC_enriched Diabetic ROIs, although it did not reach statistical significance (Figure 5F). Proliferation in PCs was previously reported to be regulated by PI3K signalling^9^. Similarly, high levels of PI3K activity were observed in the proliferative clusters PC2 and PC-like 2 and PC-like 4 in BVOs (Supplemental Figure 1C). No statistical differences were detected for non-proliferative PCs (Figure 5G).

### Niche-resolved Gene Regulatory Networks

Screening of gene expression in the ST regions highlighted a distinct profile in diabetic compared to normal BVOs. Aiming to identify microangiopathy-associated transcriptional programmes, we performed TF activity analysis across all ST regions. A panel of diabetes responsive TFs emerged (Figure 6A). The activity of ZBTB4 was enhanced in the EC_enriched Diabetic ROIs versus Normal ROIs and decreased in the Extra_Diabetic versus Normal ROIs. On the other hand, NR1H2 and ATF2 activity was reduced in EC_enriched Diabetic versus Normal ROIs and increased in the Extra_Diabetic versus Normal ROIs (Figure 6A).

**Figure 6.**
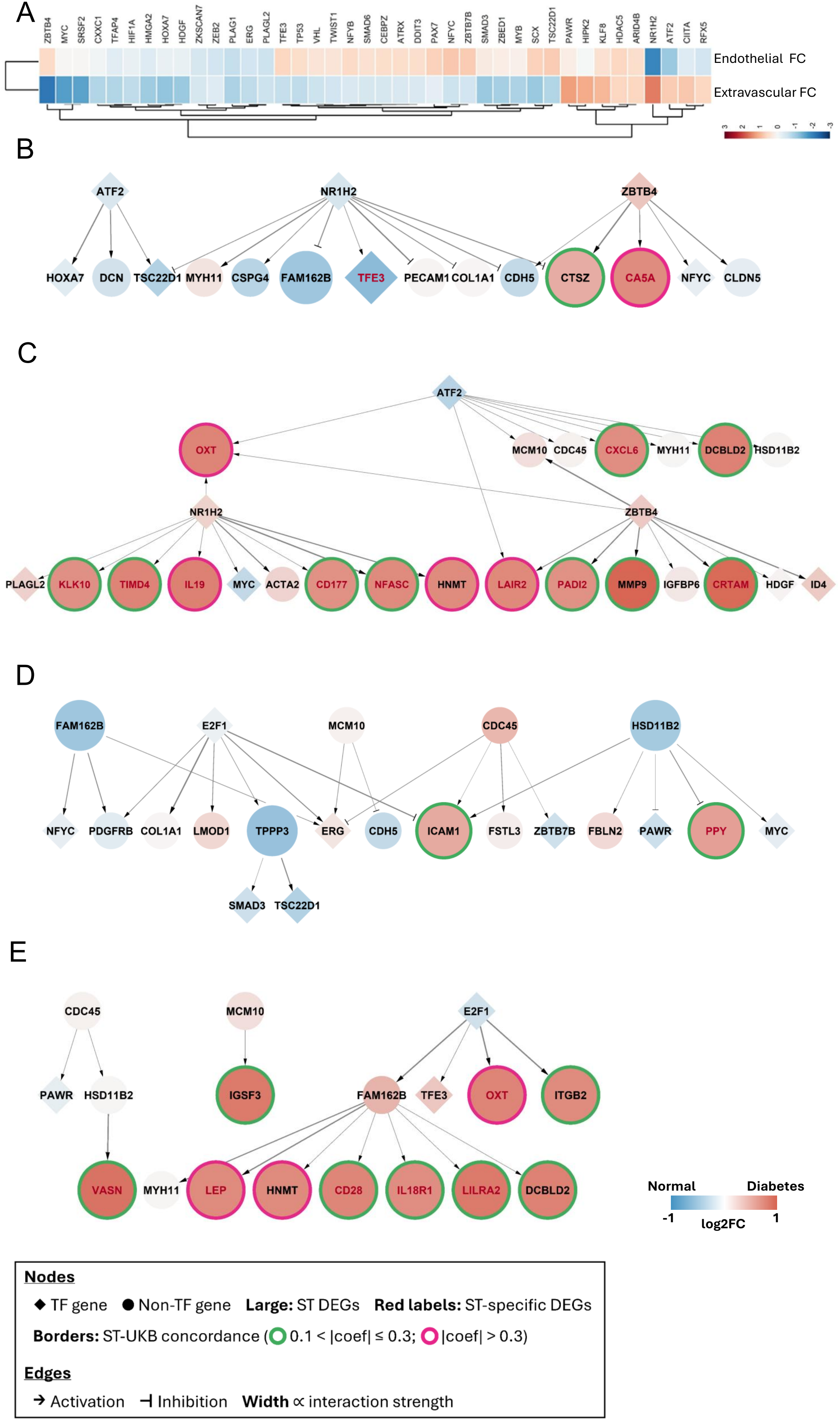
Niche-resolved transcription factor activity and inferred regulatory networks in diabetic BVOs. **A.** Heatmap of the change in TF activity between diabetic and normal BVOs in EC_enriched ROIs and Extra ROIs. Activity was inferred with decoupleR (univariate linear model, CollecTRI network) from log2 Q3-normalised GeoMx data. The top TFs are shown; red indicates higher and blue lower activity in Diabetic BVOs. Rows and columns are hierarchically clustered. **B-E.** Inferred regulatory networks (DiRec-AP, 100 bootstrap iterations; BH-adjusted P < 0.05). Networks start from the TFs ATF2, NR1H2 and ZBTB4 in EC_enriched (B) and Extra_ROIs (C), and from the marker genes CDC45, E2F1, FAM162B, HSD11B2, MCM10 and TPPP3 in EC_enriched (D) and Extra (E) regions. Targets in the predefined TF or marker gene lists are displayed. Node shape: ◆ TF; ● non-TF. Node size: larger nodes are ST DEGs. Node fill: log2FC (red, higher in Diabetic; blue, higher in Normal). Red labels: ST-specific DEGs, i.e. not significant in BVO proteomics (P < 0.05, |log2FC| > 0.5) and not validated by qPCR. Node borders: ST–UKB concordance (green, 0.1 < |coef| ≤ 0.3; magenta, |coef| > 0.3). Edges: → inferred activation; ⊣ inferred inhibition; edge width is proportional to interaction strength.

To identify transcriptional regulators of mural cell states, we simulated knockdown of the three top-ranked TFs whose activity is different between EC_enriched and Extra_ROIs of BVOs (ATF2, ZBTB4 and NR1H2), using CellOracle^26^. ATF2 was expressed at low-to-moderate levels across most mural clusters, whereas ZBTB4 and NR1H2 were enriched in contractile SMCs (Supplemental Figure 7A). All three knockdowns predicted cell-state shifts across the mural compartment (Supplemental Figure 7B). Cluster-averaged vectors showed that the largest shifts occurred in PC and Modulated SMC populations. As shown in Supplemental Figure 7C, ATF2 and NR1H2 TFs, which are predominantly active in Extra_ROIs, present similar patterns of cell differentiation when knocked down, which include dedifferentiation of Modulated SMCs and PCs (eg PC_2) to more immature states (PC_like_2 and PC_like_4). In opposite, knocking down ZBTB4, a TF that is found to be predominantly active in EC_enriched ROIs, does not significantly affect functional PCs and SMCs, but mostly lead to the differentiation of immature PCs (PC_like_4) and the differentiation of PC_like_3 cells in Fibroblast-like into fibroblast-like cells.

Identifying the downstream effectors of the TF activity is critical in understanding the context of diabetic microangiopathy. To this end, inferred regulatory network analysis integrating the diabetic responsive TFs (ATF2, NR1H2, and ZBTB4) (Figure 6B, 6C) and the novel markers for functional and proliferative PCs (CDC45, E2F1, FAM162B, HSD11B2, MCM10, and TPPP3) (Figure 6D, 6E) in the ST regions was employed. The analysis revealed a niche-resolved panel of downstream first-level targets in diabetes.

### From organoid to population: a spatially anchored, clinically associated diabetic microangiopathy signature

The association of differentially expressed effectors in specific vascular niches (Figure 7A) with diabetic microvascular complications in a clinical setting was interrogated in the UKB cohort. FSTL3 and IGFBP6 were also included in the analysis as highly deregulated targets in Extra_Diabetic versus Normal ROIs. UKB is a large prospective study and biomedical database with information on biological samples from half a million UK participants. Data from people living with type 1 (T1D) and type 2 (T2D) diabetes with nephropathy and/or retinopathy, two key microvascular complications and non-diabetics were used for this analysis. Since only patients with OLINK Explore Proteomics measurements could be used, this analysis was conducted in a subset of patients summarized in Supplemental Figure 8.

**Figure 7.**
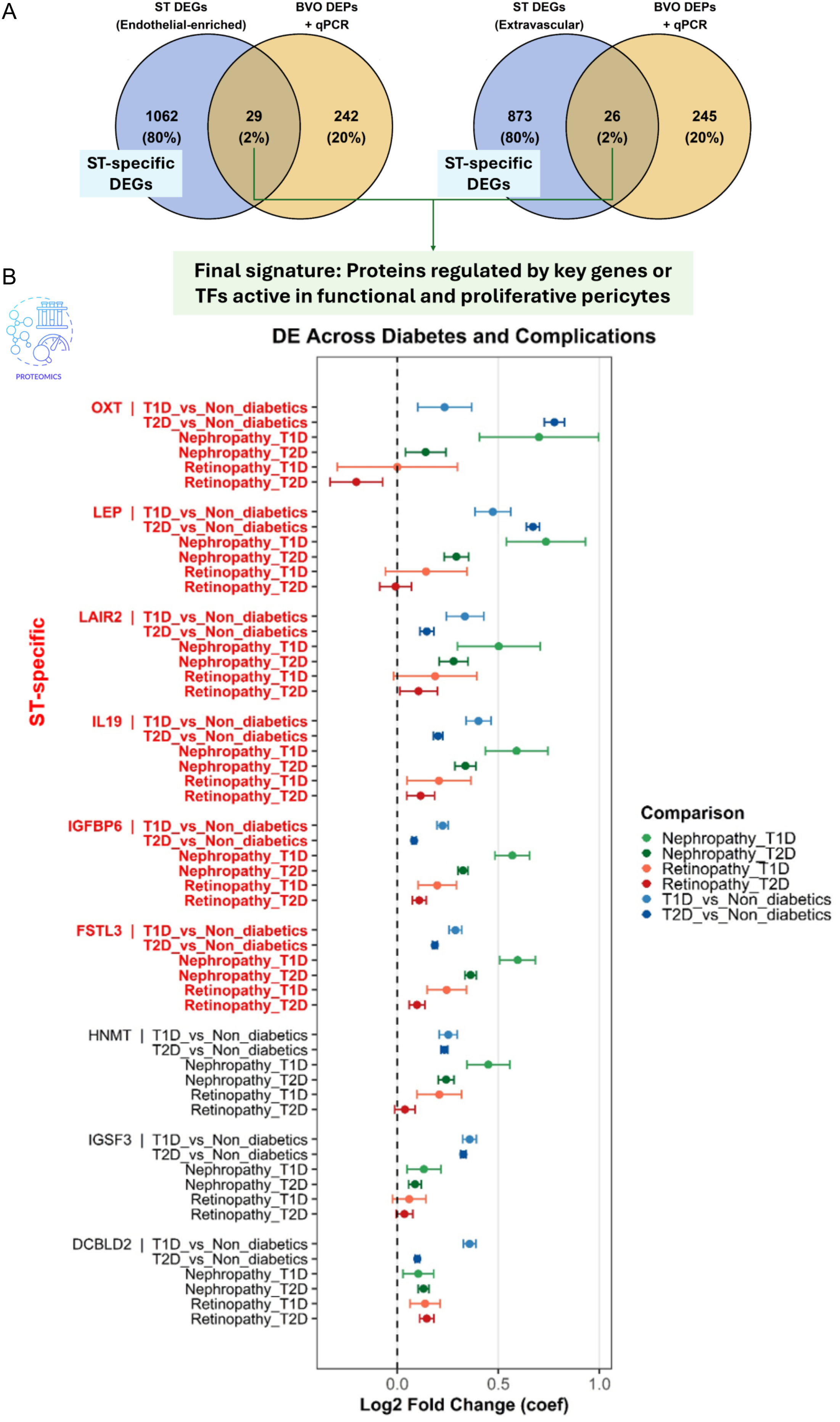
Spatially defined BVO targets are associated with diabetic microvascular complications in UK Biobank. **A.** Venn diagrams comparing ST DEGs (Diabetic vs Normal; P < 0.05, |log2FC| > 0.5) in EC_enriched (n = 1,091) and Extra (n = 899) ROIs with BVO DEPs plus qPCR-validated genes (n = 271). DEPs come from proteomics (N = 7 Diabetic, N = 9 Normal; P < 0.05, |log2FC| > 0.5). ST-specific DEGs (n = 1,062 and n = 873) were integrated with network targets (Figure 6) to define the final signature. **B.** Forest plot of plasma protein differences (OLINK Explore) in UK Biobank. Coefficients (log2 NPX difference) and 95% CIs are from limma empirical Bayes models adjusted for age and sex, with BH correction. T1D: n = 611 (231 with retinopathy, 286 with nephropathy). T2D: n = 4,944 (729 with retinopathy, 1,621 with nephropathy). Non-diabetic: n = 47,550. Red labels mark ST-specific targets; black labels mark targets also validated in bulk BVOs.

The ST-specific effectors OXT, LEP, LAIR2, IL19, IGFBP6, FSTL3 (Figure 7) were of particular interest. These targets showed the highest expression in T1D and T2D people living with nephropathy and an association with retinopathy. Likewise, HNMT, IGSF3 and DCBLD2 targets that were identified as differentially expressed in ST and validated in the bulk BVO, showed upregulation in microangiopathy.

To confirm that the identified effectors were not restricted to spatial transcriptomic measurements, we examined their expression across the scRNA-seq and bulk BVO datasets. While expression levels varied between platforms, several candidates, including HNMT, IGSF3 and DCBLD2, were consistently detected and independently validated by qPCR (Supplemental Figure 4B, Supplemental Figure 9). Hence, spatial transcriptomics enabled detection of region-specific signals that may be underrepresented in bulk analyses across heterogeneous cell populations. When validating these findings on the AoU cohort, despite the decreased numbers, it was shown that most of the significant changes remain significant, while for the rest the directionality of change was confirmed (Supplemental Figure 10).

To investigate the association of the ST signature with disease outcomes, we looked at the 10-year hazard ratio for HF CVD in T1D, T2D and non-diabetics. Overall, an increased association with adverse events was observed in all groups (T1D, T2D and non-diabetics), but IL19, FSTL3, IGFBP6 and HNMT showed an extremely strong increase in the incidence of CVD and HF for all groups (Figure 8), further highlighting their importance in the cardiovascular system. When validating these findings within the AoU, many of the changes become insignificant due to the decreased sample size and the shorter reported outcomes (5-year follow-up); however, the directionality of change is confirmed for most findings. Among the novel ST-specific biomarkers, IL19, IGFBP6 and FSTL3 still presented significant associations with CVD and HF endpoints in both the diabetic and non-diabetic subpopulations. Among the markers consistent in ST-transcriptomics and proteomics, HNMT and DCBLD2 remained significantly associated with both CVD and HF outcomes in diabetic and non-diabetic populations.

**Figure 8.**
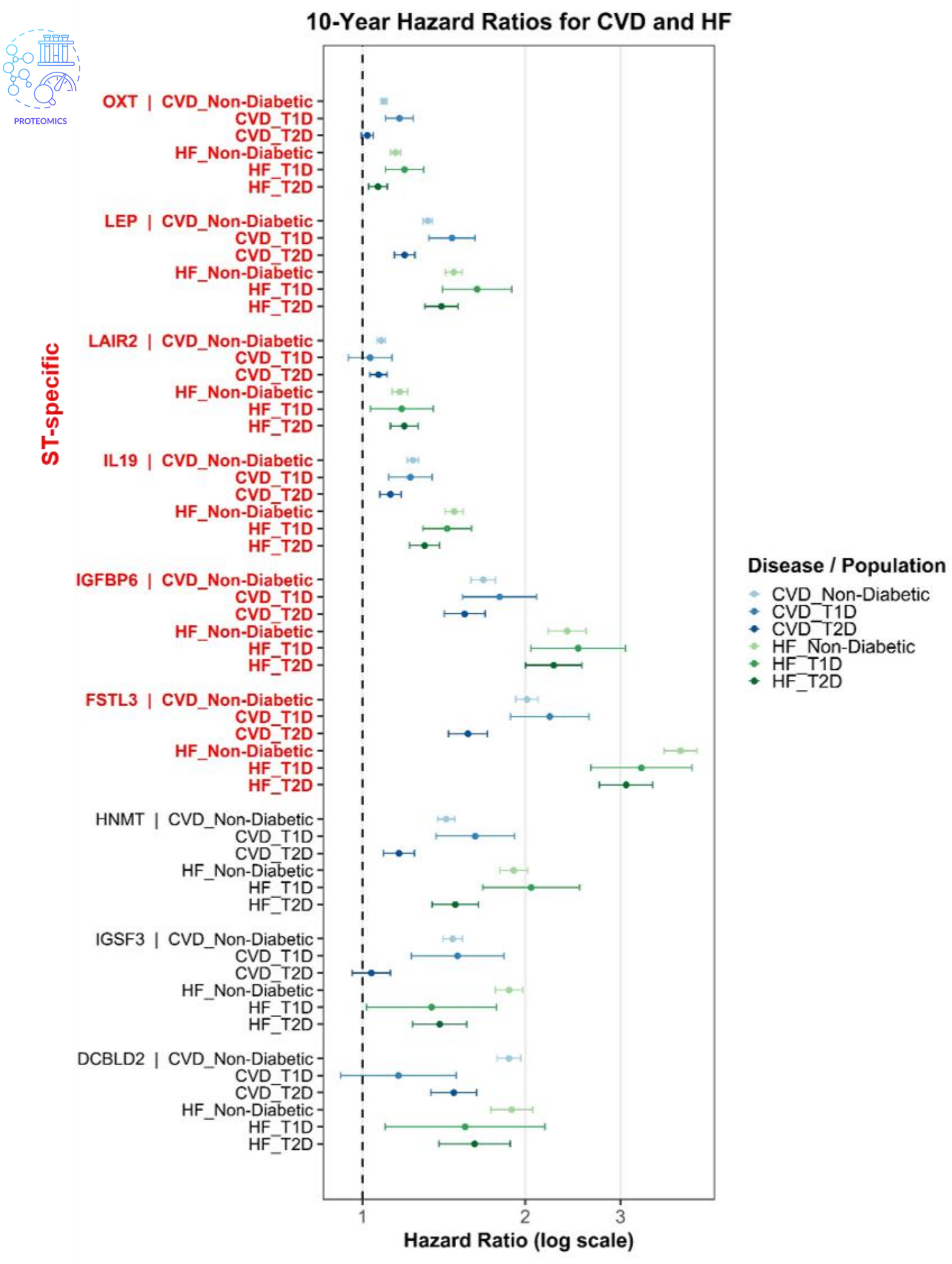
BVO-derived targets are associated with incident CVD and HF. Hazard ratios (HRs) and 95% CIs for 10-year incident CVD and HF, per 1-SD increase in plasma protein level (OLINK NPX). Results are shown for non-diabetic participants who were CVD-free at baseline. HRs are from Cox proportional hazards models adjusted for age and sex, with BH correction. The x-axis is on a log scale; the dashed line marks HR = 1. Red labels mark ST-specific targets.

## Discussion

In this study, we establish a framework for the integration of multi-omics datasets, scRNA-seq, ST and proteomics and provide an atlas of key mediators of diabetic microangiopathy. Here, for the first time, using BVOs as a human model of the microvasculature, we establish the specialized profile of functional and proliferative PCs based on their transcriptomic programmes and spatial cellular context. This functional PC profile was further confirmed in adult human tissue datasets. Finally, the ST signature we have identified displays a robust correlation with diabetic microangiopathy in the UKB and AoU clinical cohorts, highlighting the value of BVOs as a preclinical human tissue model.

Integrating multi-omics (transcriptomics and proteomics) and multi-modal (single-cell and Spatial Transcriptomics) is extremely challenging, especially when modern modalities, such as the GeoMx platform, are deployed. For this reason, we generated a reproducible pipeline that uses state-of-the-art software tools in R and Python to integrate scRNAseq data, combine them with Spatial RNA-seq and proteomics data and perform all the downstream analyses that were deployed in this manuscript. This workflow was documented and provided in a GitHub link accompanying this manuscript in an attempt to raise transparency of our findings but also to make it available for other researchers aiming to perform similar studies.

Multi-omics integrated analysis of BVOs at baseline conditions and in microvascular dysfunction revealed that two PC clusters (PC1 and PC2) associate with the capillaries and harbour the functional PCs that selectively express CSPG4, TPPP3 and FAM162B. The CSPG4 gene, which encodes NG2 proteoglycan, mediates interactions with EC and ECM and was initially considered a PC specific marker, but its expression has now been reported in other mural cells^37^. The tubulin polymerization promoting protein 3 (TPPP3) functions as a microtubule organizer regulating microtubule dynamics, protein polymerization and bundling^38^. It was shown to mediate tissue regeneration in the mouse tendon^39^ and its depletion resulted in inhibition of cell proliferation^40^. FAM162B is a novel gene, encoded on chromosome 6, that is predicted to encode a membrane protein of a yet unknown function. In silico perturbation of FAM162B predicts a shift of pericytes towards a more immature state (Supplemental Figure 7D). High expression of FAM162B in PCs was also observed in scRNA-seq datasets and in ST analysis of adult coronary artery sections^41^ and its specificity in being expressed in pericytes was confirmed in both snRNAseq and snATACseq data of human coronary arteries^35^ as well as in the single-cell atlas of human heart failure with preserved ejection fraction^36^. The association of FAM162B with microvascular dysfunction is validated in AoU cohort by associating carriers of LoF variants of this gene with elevated risks of microvascular dysfunction-related disorders and reduced eGFR. Further work will clarify the role of FAM162B in the microvasculature.

Intriguingly, our analysis shows that the two PC clusters that reside on capillaries (PC1 and PC2) are clearly distinct. In PC1, gene enrichment analysis underlines the role of this cluster in interactions mediated by cell adhesion, ECM deposition and cytoskeleton reorganization, while in PC2, proliferation is the predominant feature. Although the role of proliferating PCs in capillaries in humans is unknown, in mice it has been linked to maturity, with immature PCs being permissive to cell cycle progression. Using a reporter mouse model and comparing the onset and later stages of angiogenesis, Figueiredo et al demonstrated that PCs exhibit a high proliferation rate at the onset of angiogenesis and then enter quiescence at the early time of vascular remodeling in a process that is dependent on PI3K signaling^9^. In the mouse brain, Piezo1 activation was shown to upregulate Notch signalling in ECs^42^ and promote PC proliferation, indicating that PC maturation is linked to ECs and vessel development^9,43^.

Notably, high expression of proliferation markers was also detected in PC-like 2 and PC-like 4 clusters that are enriched in Extra_ROIs. In line with the data from mouse models, in BVOs pseudotime and trajectory analysis highlighted further transition of the PC-like 4, PC-like 2 and PC2 clusters to PC1. It is tempting to speculate that PC1 represent the quiescent PCs derived from the transition of PC2 to a non-proliferative state. Interestingly, all proliferative clusters (PC-like 4, PC-like 2 and PC2) in BVOs displayed increased levels of PI3K pathway activity as reported previously in the mouse tissue.

Transcriptomic analysis in a spatial cellular context uncovered an unexpected finding for the TF activity linked to microangiopathy. Among the top 40 TF that drive transcription programs in the diabetic and normal BVOs, two-thirds displayed reverse activation patterns in EC_enriched ROIs compared Extra_ROIs. The most pronounced changes in activity were identified for ATF2, NR1H2 and ZBTB4. All of them control processes linked to angiogenesis and metabolism. ATF2 is a key regulator of apoptosis, inflammation and angiogenesis that drives its transcriptional programme through dimerization with members of the AP-1 family^44,45^. NR1H2, also known as liver X receptor beta (LXRβ), is a nuclear receptor that regulates lipid and cholesterol metabolism, glucose homeostasis, and immune response^46^. LXRβ-deficient mice have lower basal insulin levels and, on a normal diet, are glucose intolerant due to impaired glucose-induced insulin secretion^47^. Further studies indicated a role for NR1H2 in diabetic nephropathy in mice^48^. In humans, a significant association of NR1H2 genetic variants and the risk of developing diabetes has been reported^49^. ZBTB4 is a transcription factor with an affinity for binding to methylated DNA in a sequence-specific manner. It also binds certain specific nonmethylated sequences, albeit with lower affinity^50^. ZBTB4 represses transcription through the recruitment of histone deacetylases and is considered an essential component in maintaining genomic stability in mammals^51^. ZBTB4 has been previously reported as a regulator of inflammation^52^, but its role in the vasculature is largely unknown.

Follow-up inferred regulatory network analysis was based on the identified PC markers, TF activity, and differentially expressed genes in ST. This analysis revealed a BVO-derived ST signature consisting of FSTL3, IGFBP6, IL19 and HNMT genes. These are mostly novel regulators, and their mechanisms of function are not well understood, but inflammation and metabolism seem to be the predominant pathways that are affected. Follistatin-like 3 (FSTL3) is a circulating glycoprotein that can inhibit TGF-*β* signalling by binding to activin A and myostatin, affecting glucose and fat homeostasis in mice^53^. In humans, FSTL3 was reported to increase in obesity independently of the glycemic state^54^. In our study, FSTL3 displayed higher expression in T1D and T2D people living with nephropathy (UKB and AoU cohorts) or retinopathy (UKB cohort). IGF Binding Protein 6 (IGFBP6), another dysregulated gene, is a member of the IGFBP family with preferential binding to IGF2. It was shown to restrain vascular inflammation and atherosclerosis^55^, while in the kidney, inhibition of IGFBP6 alleviated renal cellular senescence and fibrosis^56^. Confirming our findings in the UKB and AoU, in a different clinical cohort of patients living with T1D with vascular complications, higher levels of serum IGFBP6 were reported compared to patients without any complication^57^. IL-19, which was found at increased levels in diabetic microangiopathy in the UKB and the AoU, is a member of the IL-10 family with anti-inflammatory and proangiogenic properties^58^. In humans, IL19 was associated with various inflammatory diseases^59^ and IL-19 levels were significantly elevated in patients with diabetic nephropathy^60,61^. Histamine N-methyltransferase (HNMT), which showed a strong association with diabetic nephropathy in the UKB and the AoU cohorts, is enzymatically inactivating and degrading histamine through n-methylation. Histamine was involved in the development of atherosclerosis in apoE knockout mice by regulating inflammation, and this effect appears to be independent of serum cholesterol levels^62^. In humans, higher levels of HNMT in diabetic vessels from sections of lower limb amputation compared to healthy controls were detected, but its role in the vasculature is still unclear^63^.

Finally, the robust link between the ST signature in BVOs and diabetic microangiopathy in the UKB and AoU clinical cohorts was associated with high risk of CVD and HF events, indicating that the ST signature could inform the development of new clinical interventions.

## Limitations

Although BVOs are an attractive human preclinical model to provide an atlas of key mediators of diabetic microangiopathy, there are some notable limitations to the system. Firstly, BVOs are derived from iPS cells and hence they represent immature tissue units. Despite this limitation, BVOs capture the pericyte specialization that emerged from scRNA-seq studies in human tissue specimens and was missing in mouse models. This finding indicates that BVOs show sufficient similarity to human adult tissue to facilitate these studies. Secondly, the ST molecular signature in BVOs includes regulators detected at very low levels. Intriguingly, this ST signature is reflected in the clinical setting in both the UKB and AoU cohorts, indicating perhaps that in patients, the observed differential expression in plasma represents the combined contribution of multiple different organs or tissues. Hence, BVOs are useful as they provide a readout for the differential expression of a panel of regulators of disease and can enable mechanistic studies to understand their translational potential as novel therapeutic targets.

## Conclusions

Here, we establish an integrated multi-omics workflow to provide an atlas of key mediators of diabetic microangiopathy. Employing BVOs as a human preclinical tissue model, we characterize the functional PCs on the microvasculature, the PC-like populations that reside in the extravascular space and identify genes specific to vascular niches. The workflow we have established, can be directly applied to human tissue and lead to the detection of a clinically associated signature of diabetic microangiopathy that could pave the way for novel therapeutic applications.

## Acknowledgements

AZ conceived the idea, AZ and KT designed experiments and analysis. LB, SR, AP, SA, IS, and AZ performed experiments. TP performed the bioinformatic analysis of the proteomic dataset and the inferred network. KT, RO and SK performed the UKB and AoU analysis. All the authors participated in data collection and interpretation. AZ drafted the manuscript with critical revision feedback from all other authors. All authors read and approved the final manuscript.

## Data availability

The GeoMX ST datasets and integrated scRNAseq dataset will be made available upon request.

The proteomics dataset analysed during the current study has been deposited in the ProteomeXchange Consortium via the PRIDE partner repository under the dataset identifier PXD079790.

## Supplemental Figures

**Supplemental Figure 1.**
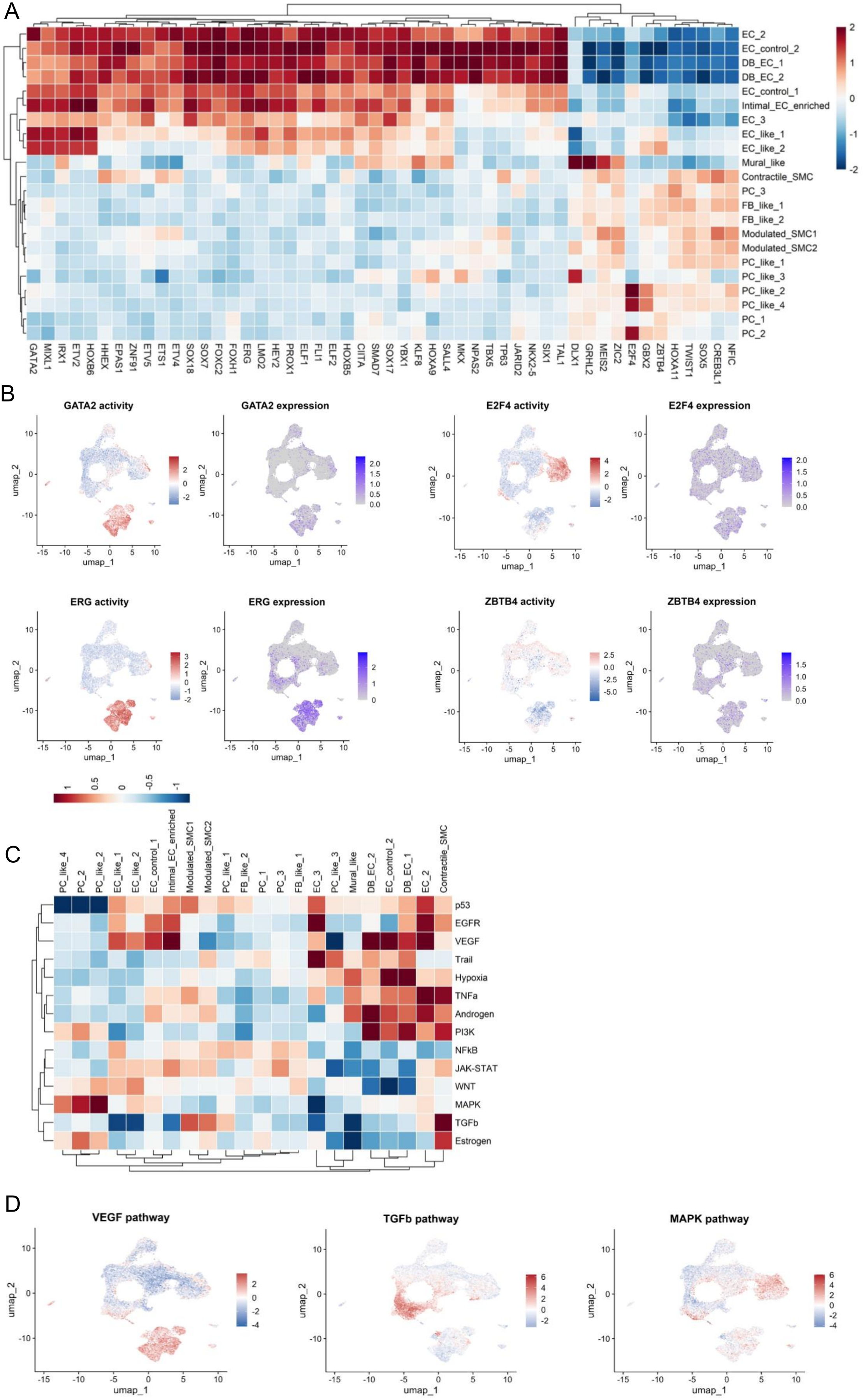
Transcription factor and pathway activity in the integrated BVO scRNA-seq atlas. **A.** Heatmap of TF activity across the 22 clusters, inferred with decoupleR (ULM, CollecTRI) and averaged per cluster. The 50 most variable TFs are shown; colour shows scaled activity. **B.** UMAPs of TF activity (left) and gene expression (right) for GATA2, E2F4, ERG and ZBTB4. **C.** Heatmap of PROGENy pathway activity across clusters; colour shows scaled activity. **D.** UMAPs of VEGF, TGF-β and MAPK pathway activity.

**Supplemental Figure 2.**
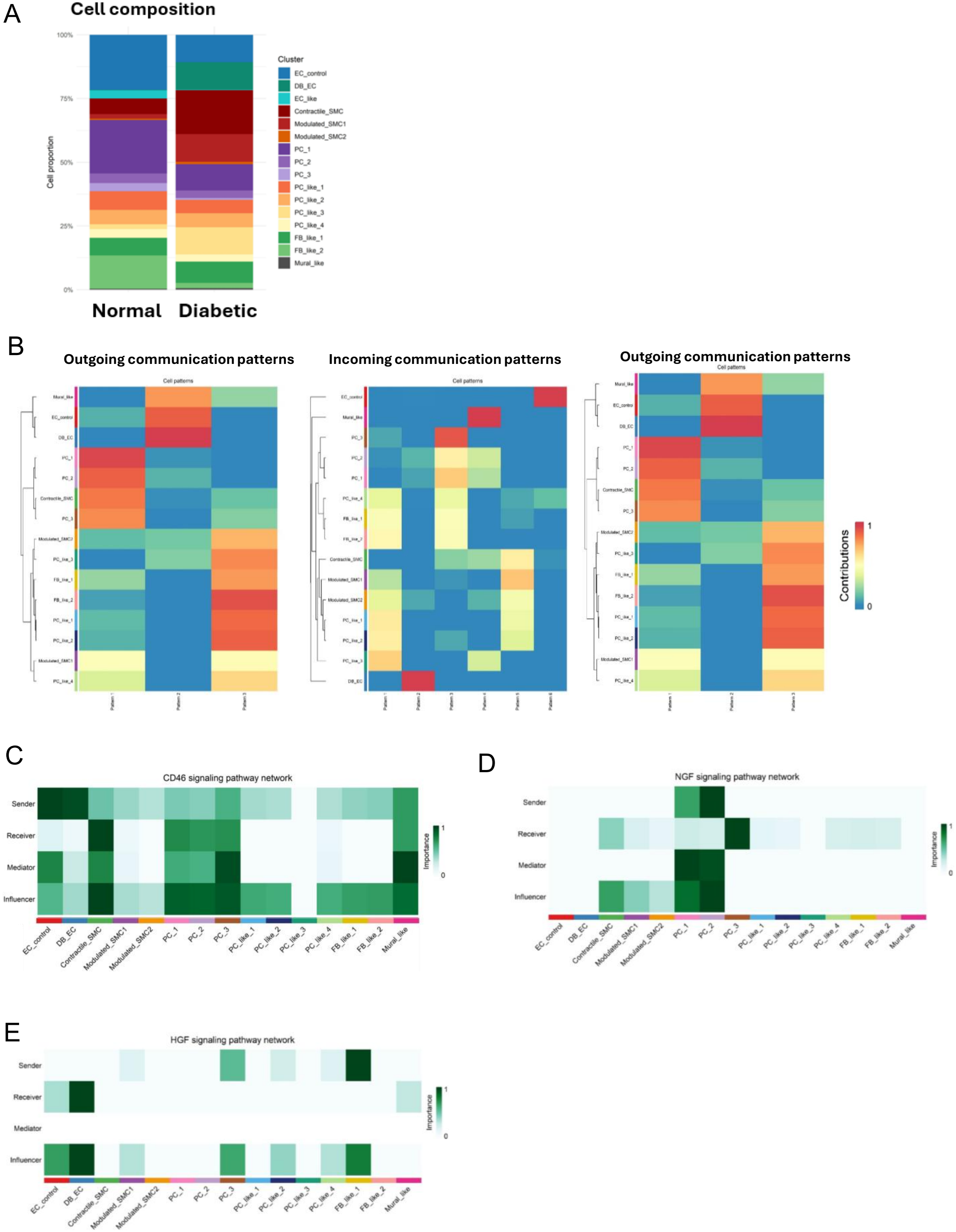
Cell–cell communication in BVOs inferred with CellChat. **A.** Cell composition in Normal and Diabetic BVOs as assessed by scRNAseq. **B.** Outgoing (left) and incoming (right) communication patterns. Heatmaps show the contribution of each cluster to each pattern. **C-E.** Signalling-role heatmaps (sender, receiver, mediator, influencer) for the CD46 (C) NGF (D) and HGF (E) pathways. Colour shows relative importance. EC clusters are grouped as EC_control and DB_EC according to their enrichment in cells from control or diabetic BVOs.

**Supplemental Figure 3.**
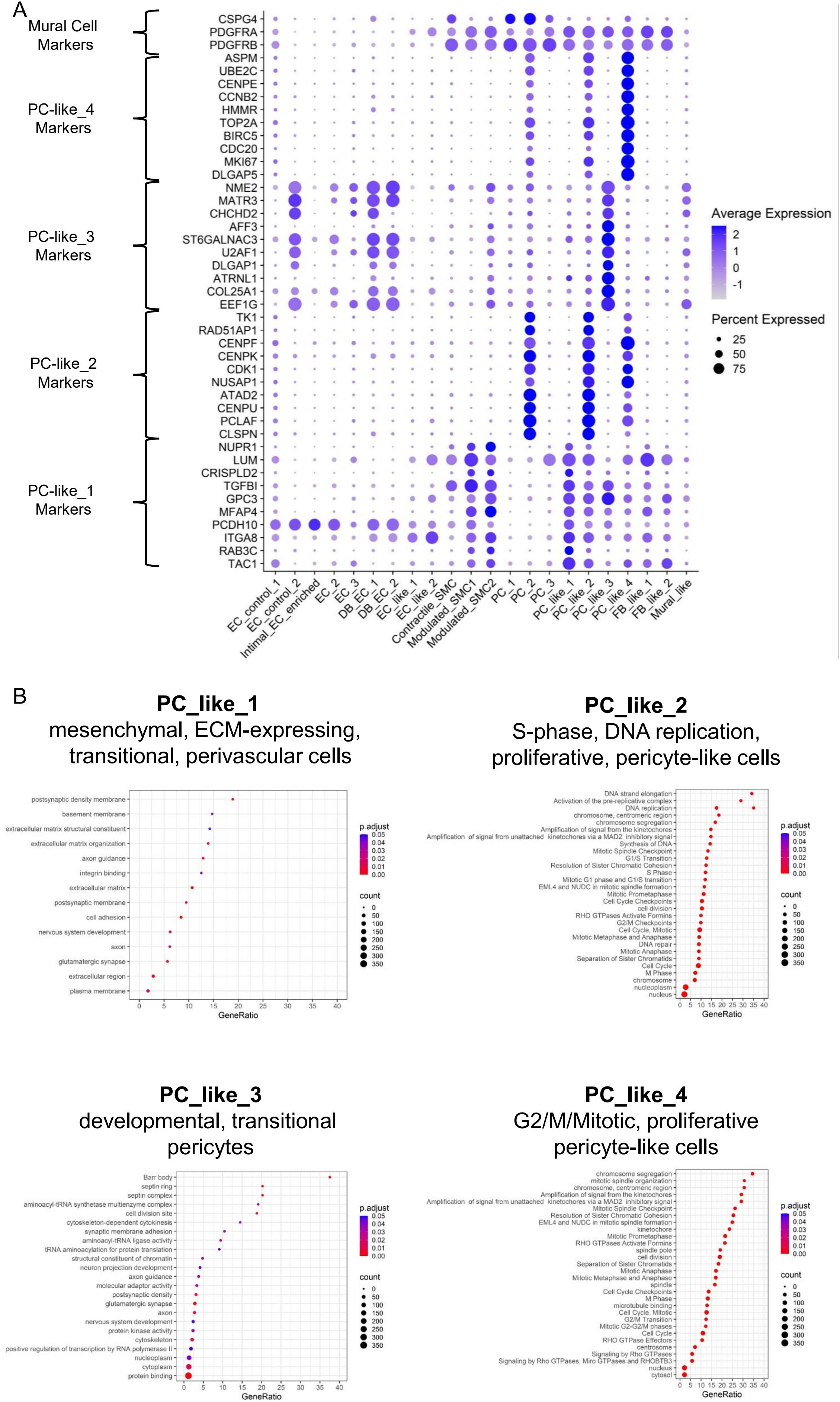
Characterisation of PC-like clusters. **A.** Dot plot of mural markers (CSPG4, PDGFRA, PDGFRB) and the top 10 markers of PC_like_1–4 across all clusters. Dot size shows the percentage of cells expressing each gene; colour shows scaled average expression. **B.** DAVID enrichment of PC_like_1–4 marker genes, with each cluster’s proposed annotation. Dot size shows gene count; colour shows BH-adjusted P.

**Supplemental Figure 4.**
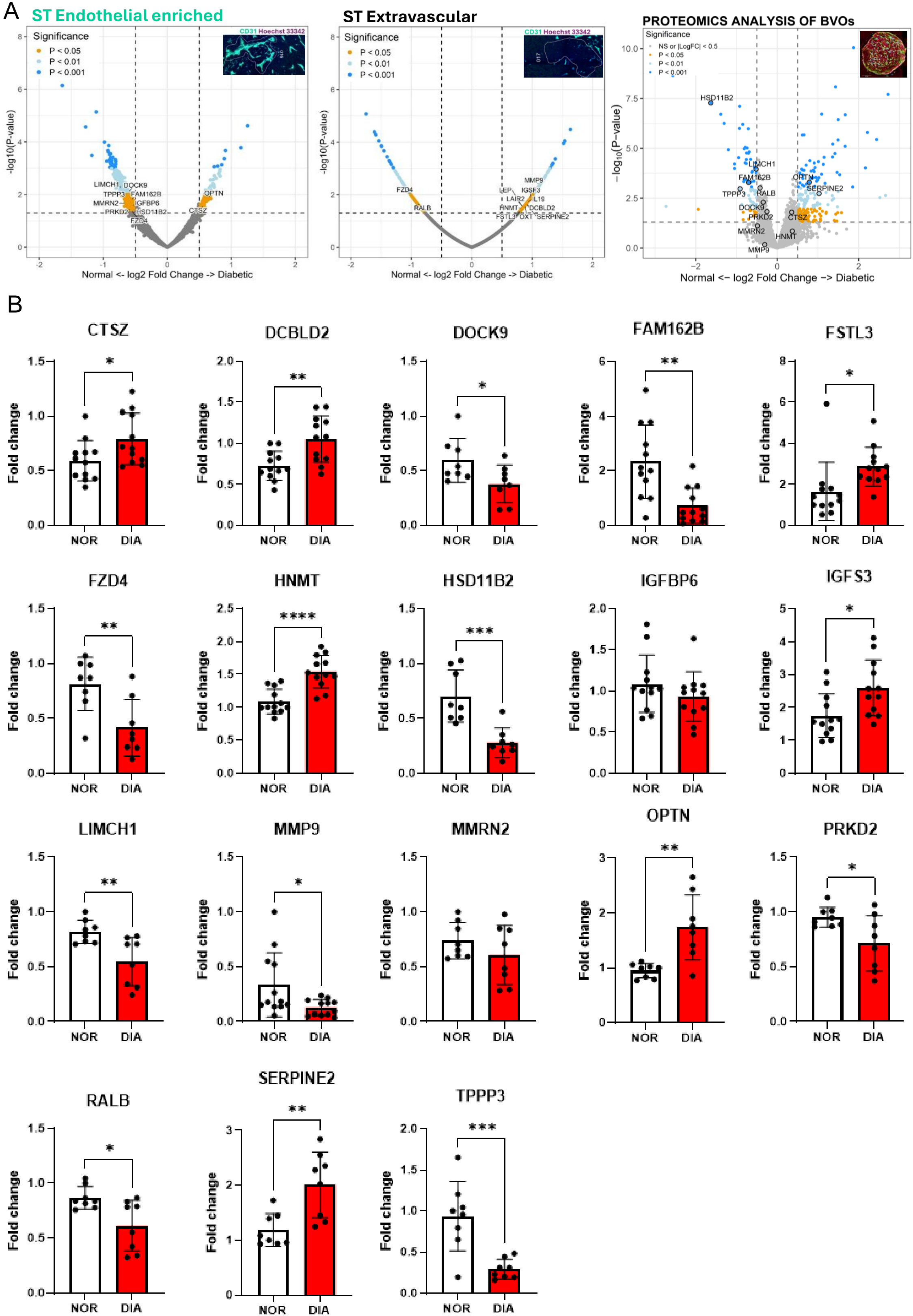
Cross-validation of spatial transcriptomic targets by proteomics and qPCR. **A.** Volcano plots of differential expression between Diabetic and Normal BVOs in EC_enriched ROIs (left) and Extra_ROIs (middle) by GeoMx ST, and in whole-BVO proteomics (right; N = 7 Diabetic, N = 9 Normal; limma empirical Bayes). Thresholds and colours are as in Figure 4A. Labelled genes and proteins are those dysregulated in both ST and proteomics. **B.** Gene expression as assessed by qPCR of ST targets in Normal (NOR) versus Diabetic (DIA) BVOs. TUBB4B was used as a normalization control. Bars show mean ± [SD]; each dot is one BVO (n = 8-12 BVOs per group). Unpaired ttest; *P ≤ 0.05, **P ≤ 0.01, ***P ≤ 0.001, ****P ≤ 0.0001.

**Supplemental Figure 5.**
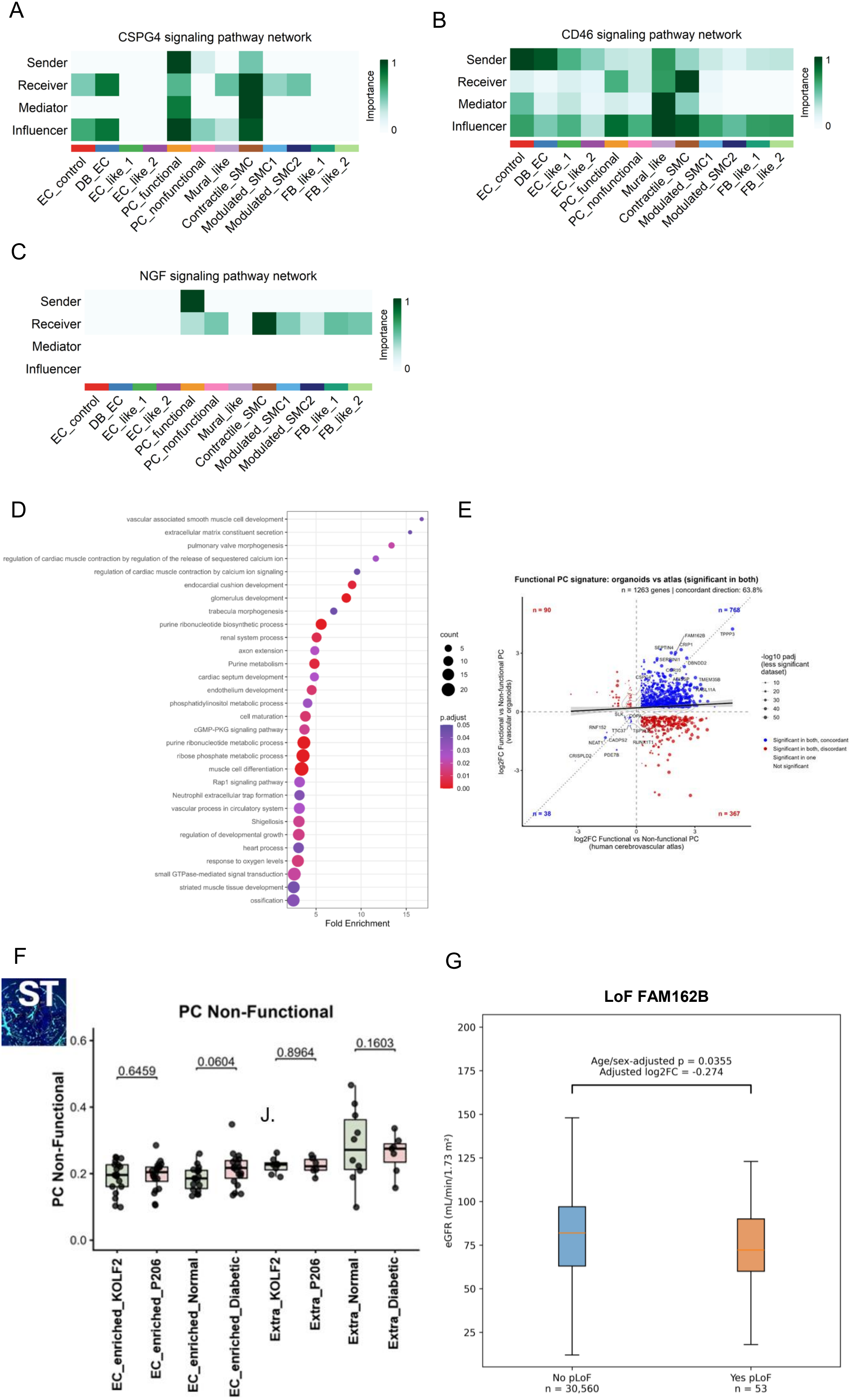
Characterisation of functional and non-functional pericytes. **A-C.** CellChat signalling-role heatmaps for the CSPG4 (A), CD46 (B) and NGF (C) pathways, with pericytes split into functional (CSPG4^+^FAM162B^+^TPPP3^+^) and non-functional subsets. **D.** DAVID enrichment of genes upregulated in functional versus non-functional pericytes. Dot size shows gene count; colour shows BH-adjusted P. **E.** Functional versus non-functional pericyte log2 fold changes in the BVO atlas (y-axis) and the human cerebrovascular atlas¹⁹ (x-axis), for the 1,263 genes significant in both datasets. Blue points are statistically significantly concordant in both studies: n = 768 up in both, n = 38 down in both. Red points are discordant: n = 90 and n = 367. Point size shows –log10-adjusted P in the less significant dataset. The solid line is a linear fit with 95% CI; the dotted line is the identity line. **F.** RCTD-estimated proportion of non-functional pericytes in EC_enriched ROIs and Extra ROIs of KOLF2, P206, Normal and Diabetic BVOs. Boxes and dots are as in Figure 3; P values are from limma empirical Bayes tests, BH-adjusted. **G.** Boxplot comparing the eGFR values of FAM162B LoF variant carriers against the non-carriers in the AoU study. Ebayes test was used for statistical inference, correcting for Age and Sex.

**Supplemental Figure 6.**
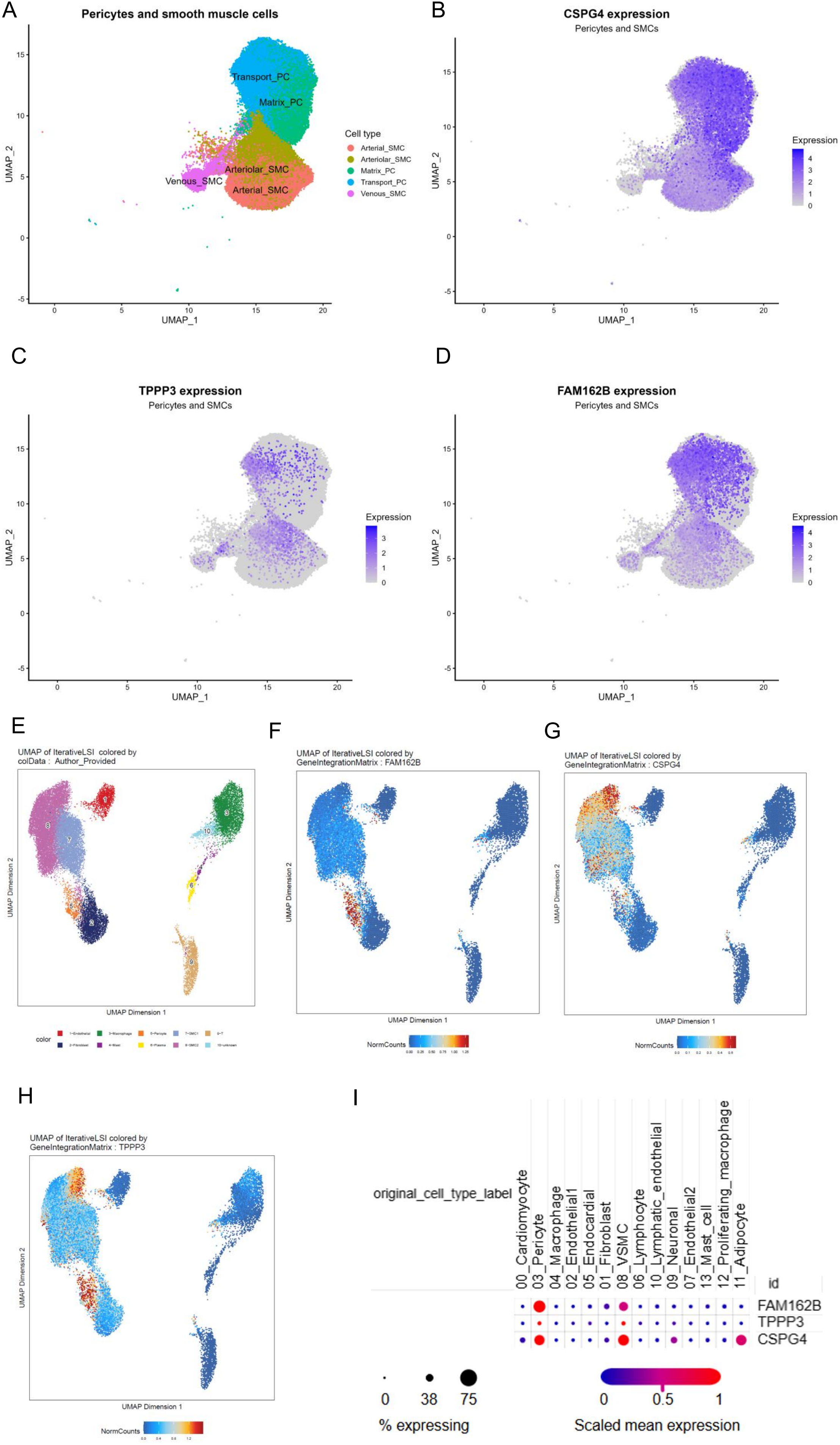
Functional pericyte markers in the adult human cerebrovascular atlas. **A.** UMAP of pericytes and SMCs from the integrated human cerebrovascular atlas¹⁹, coloured by annotation: arterial SMC, arteriolar SMC, venous SMC, matrix PC and transport PC. **B-D.** Expression of CSPG4 (B), TPPP3 (C) and FAM162B (D). **E.** Clustering of Turner et al (2022) coronary artery sample cells using Plaqueview portal (https://plaqviewatac.pods.uvarc.io/). **F-H.** Combined expression and chromatin accessibility score on coronary artery sample cells of FAM162B, CSPG4 and TPPP3 using Plaqueview portal. **I.** Dotplot showing the expression of FAM162B, CSPG4 and TPPP3 in cell clusters of the single-cell atlas of human heart failure with preserved ejection fraction.

**Supplemental Figure 7.**
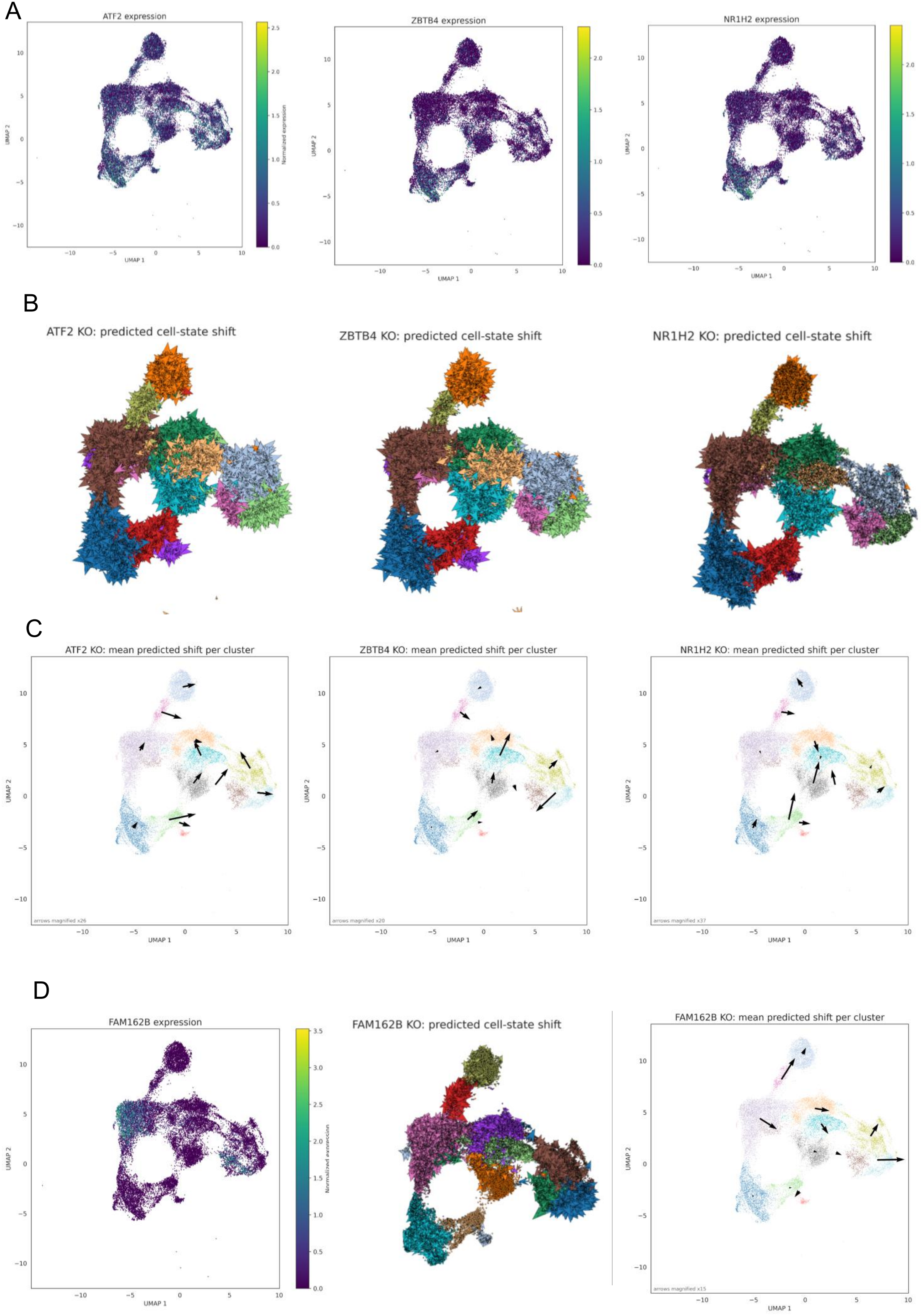
In silico TF perturbation in BVO mural cells. **A.** UMAPs of ATF2, ZBTB4 and NR1H2 expression in mural cells of the integrated BVO scRNA-seq atlas. **B.** Per-cell predicted cell-state shifts after in silico knockout of ATF2, ZBTB4 or NR1H2 with CellOracle (k = 200 nearest neighbours; 3 propagation steps. Cells are coloured by cluster. **C.** Mean predicted shift per cluster. Arrow length is proportional to the predicted shift. **D.** In silico perturbation analysis for FAM162B, UMAP, per-cell predicted cell-state shifts and mean predicted shift per cluster are shown.

**Supplemental Figure 8.**
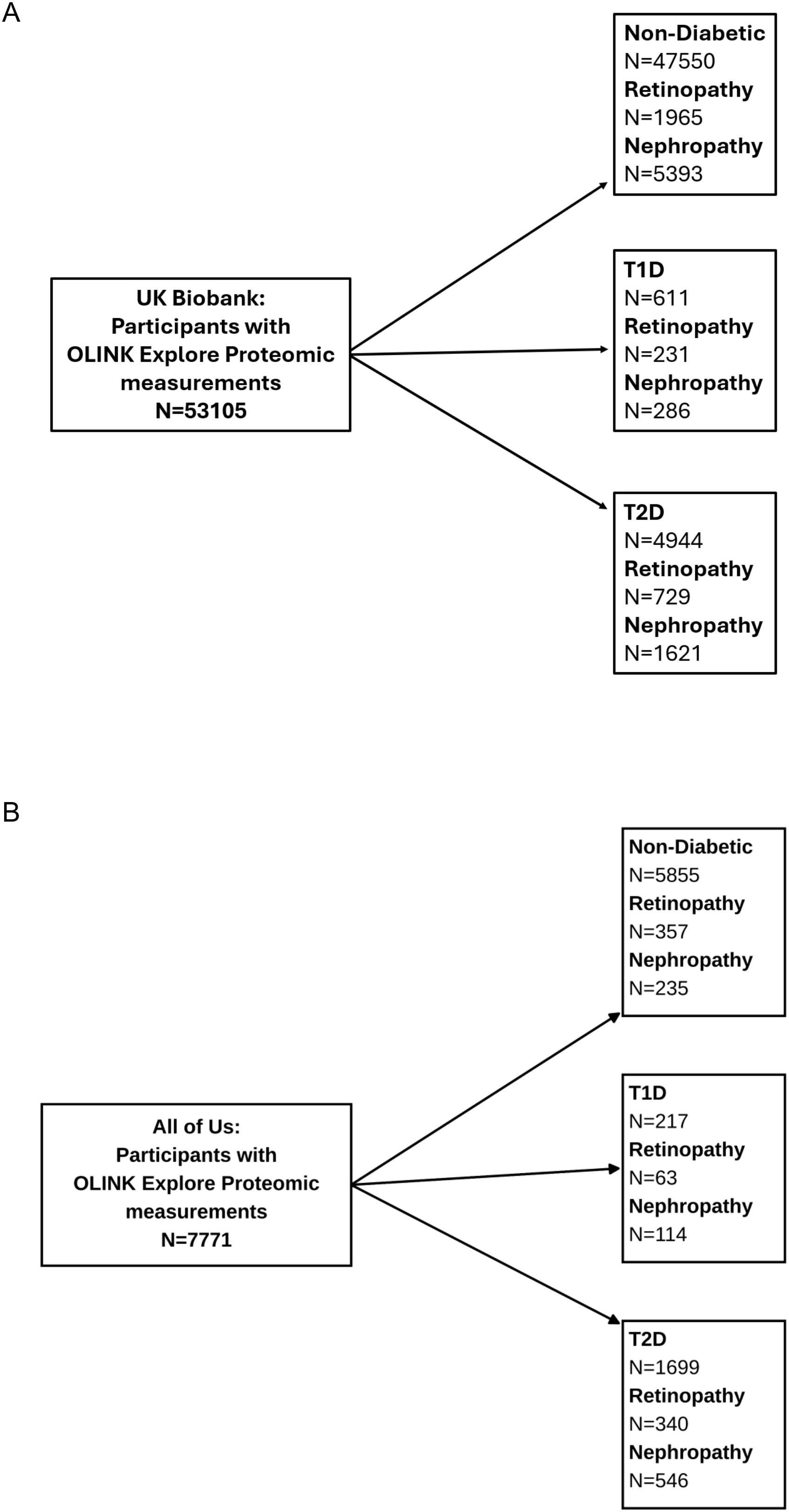
**A.** UKB participants with OLINK Explore Proteomic measurements and non-missing diagnostic status, age and sex. **B.** AoU participants with OLINK Explore Proteomic measurements and non-missing diagnostic status, age and sex.

**Supplemental Figure 9.**
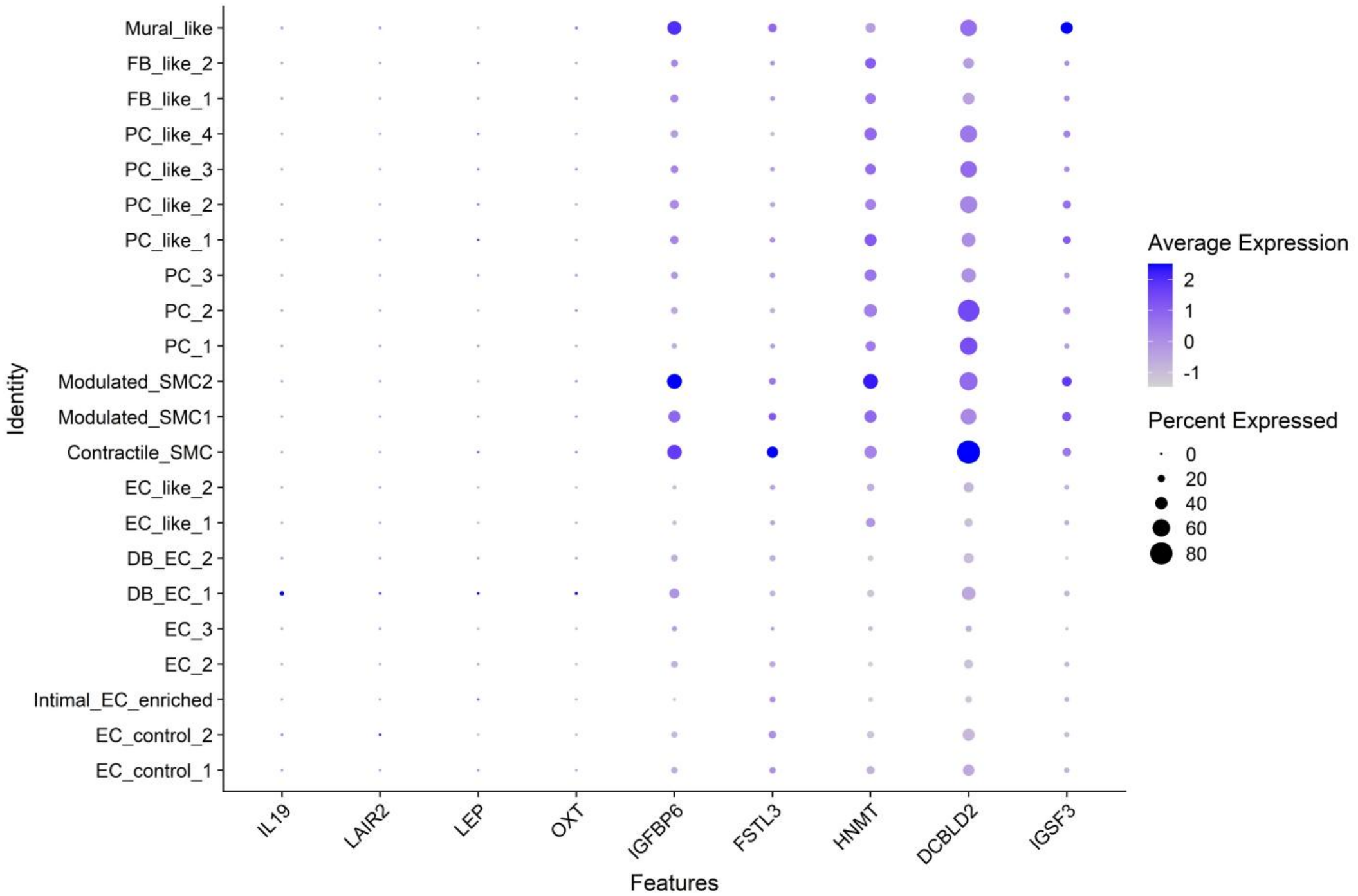
Expression of UKB-associated microvascular effectors across BVO scRNA-seq cell populations. Dot size indicates the percentage of expressing cells and colour intensity represents average gene expression.

**Supplemental Figure 10.**
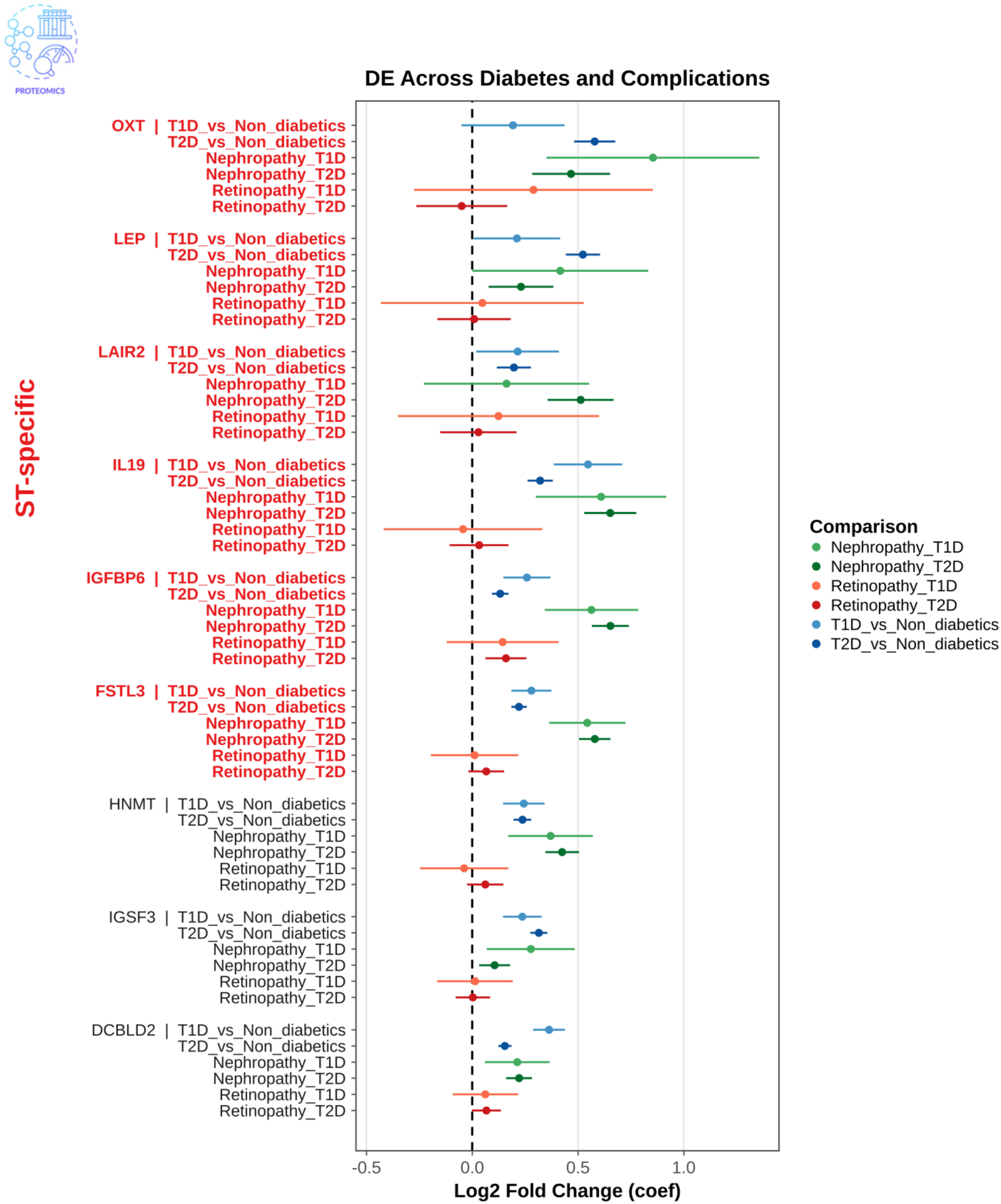
Validation of BVO-derived targets’ association with diabetes diagnosis and its complications in the AoU cohort.

**Supplemental Figure 11.**
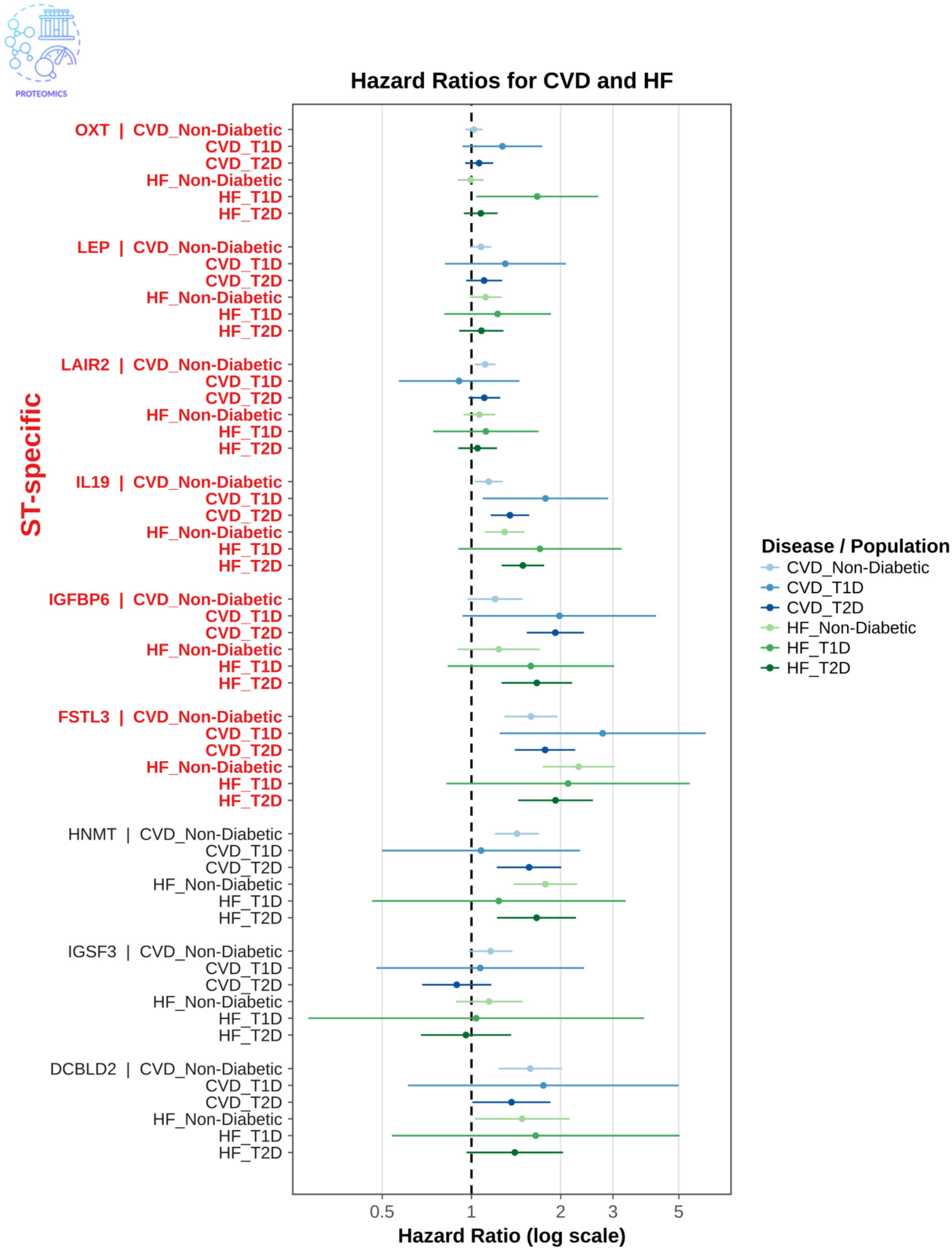
Validation of BVO-derived targets’ association with incident CVD and HF in the AoU cohort.

**Supplemental Table S1.** List of Primary antibodies.

| **Target** | **Host species** | **Supplier** | **Catalogue No.** | **Dilution (IF)** | **Application** |
|---|---|---|---|---|---|
| **CD31 (PECAM-1)** | Rabbit monoclonal | Abcam | ab28364 | 1:100 | IF on cryosections |
| **NG2** | Mouse monoclonal | Invitrogen (A Bioscience™) | 14-5760-82 | 1:100 | IF on cryosections |
| **TPPP3** | Rabbit polyclonal | Atlas Antibodies (Prestige) | HPA061891 | 1:100 | IF on cryosections |
| **FAM162B** | Rabbit polyclonal | Invitrogen (Thermo Fisher) | PA5-63843 | 1:100 | IF on cryosections |
| **HSD11B2** | Rabbit polyclonal | Invitrogen (Thermo Fisher) | PA5-79399 | 1:100 | IF on cryosections |

**Supplemental Table S2.** List of Secondary antibodies.

| **Secondary antibody** | **Host species** | **Fluorophore** | **Supplier** | **Catalogue No.** | **Dilution (IF)** | **Application** |
|---|---|---|---|---|---|---|
| **Anti-Sheep IgG (H+L)** | Donkey | Alexa Fluor 488 | Invitrogen | A-11015 | 1:250 | IF detection of sheep primaries |
| **Anti-Rabbit IgG (H+L)** | Goat | Alexa Fluor 647 | Invitrogen | A32795 | 1:250 | IF detection of rabbit primaries |
| **Anti-Mouse IgG (H+L)** | Donkey | Alexa Fluor 555 | Invitrogen | A32773 | 1:250 | IF detection of mouse primaries |

**Supplemental Table S3.**
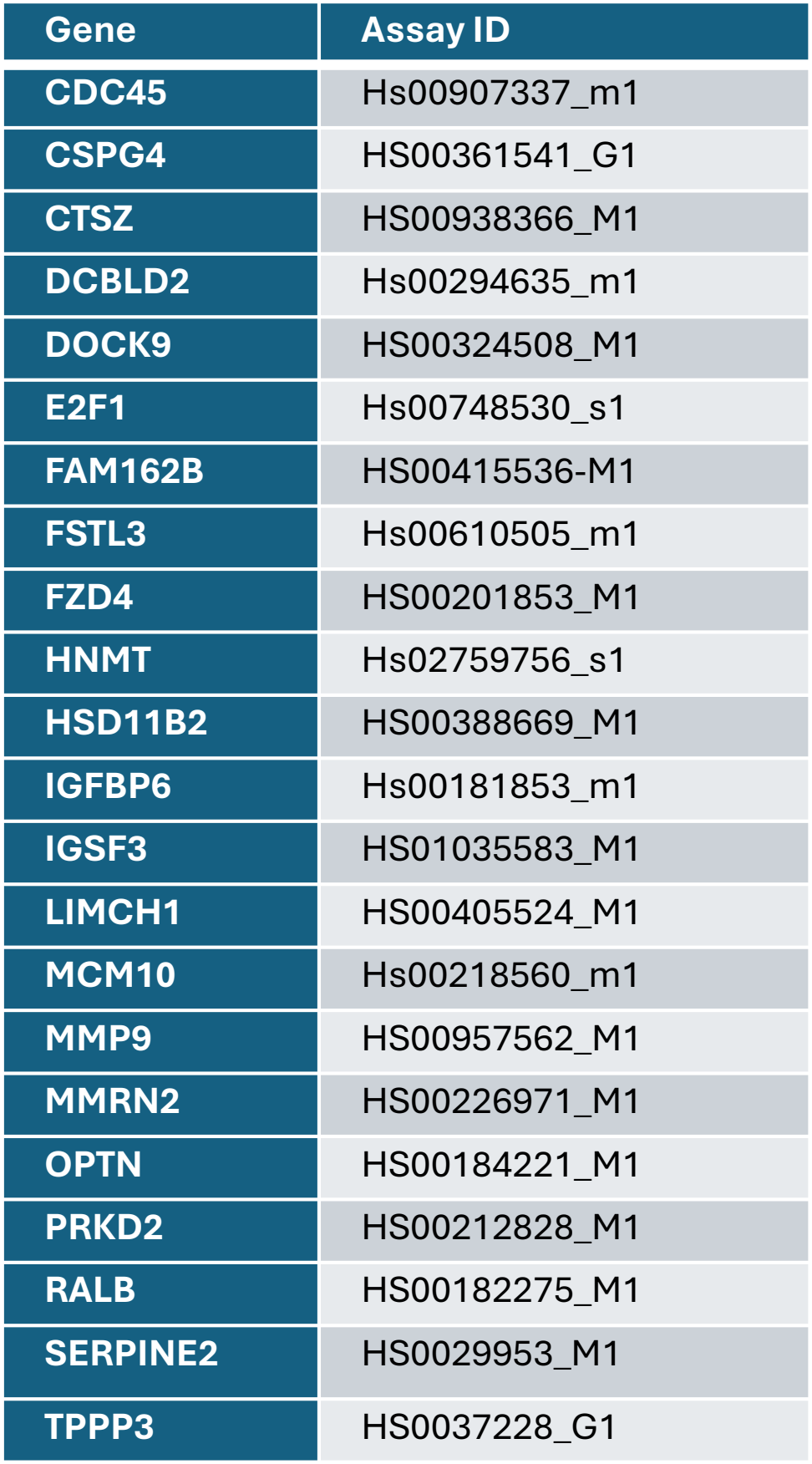
List of TaqMan gene expression assays.

| **Gene** | **Assay ID** |
|---|---|
| **CDC45** | Hs00907337_m1 |
| **CSPG4** | HS00361541_G1 |
| **CTSZ** | HS00938366_M1 |
| **DCBLD2** | Hs00294635_m1 |
| **DOCK9** | HS00324508_M1 |
| **E2F1** | Hs00748530_s1 |
| **FAM162B** | HS00415536-M1 |
| **FSTL3** | Hs00610505_m1 |
| **FZD4** | HS00201853_M1 |
| **HNMT** | Hs02759756_s1 |
| **HSD11B2** | HS00388669_M1 |
| **IGFBP6** | Hs00181853_m1 |
| **IGSF3** | HS01035583_M1 |
| **LIMCH1** | HS00405524_M1 |
| **MCM10** | Hs00218560_m1 |
| **MMP9** | HS00957562_M1 |
| **MMRN2** | HS00226971_M1 |
| **OPTN** | HS00184221_M1 |
| **PRKD2** | HS00212828_M1 |
| **RALB** | HS00182275_M1 |
| **SERPINE2** | HS0029953_M1 |
| **TPPP3** | HS0037228_G1 |

**Supplemental Table S4.** FAM162B variants in AoU cohort.

| **Chr** | **Start** | **End** | **Gene** | **Ref** | **Alt** | **Function** | **Function of Variant** | **AoU_AC** | **AoU_AN** |
|---|---|---|---|---|---|---|---|---|---|
| **chr6** | **116765146** | **116765146** | **FAM162B** | **C** | **A** | **splicing** | **.** | **642** | **829526** |
| **chr6** | **116752686** | **116752686** | **FAM162B** | **G** | **A** | **exonic** | **stopgain** | **90** | **784860** |
| **chr6** | **116765414** | **116765414** | **FAM162B** | **G** | **-** | **exonic** | **frameshift deletion** | **31** | **828254** |

